# Multi-omics integration identifies a plasma biomarker panel for distinguishing benign and malignant pulmonary nodules with machine learning model development

**DOI:** 10.64898/2026.11.27.26368971

**Authors:** Wenzhuo Mu, Jiahao Zhang, Xiangyun Li, Xiaohong Bao, Jing Zhou, Hao Fan, Qi Chen, Baofu Chen, Lei Zhang, Ji-Cheng Li

## Abstract

**Background:** Accurate classification of pulmonary nodules according to their malignant potential is essential for early lung cancer detection and clinical management. Although low-dose computed tomography (LDCT) has substantially improved pulmonary nodule detection, its relatively high false-positive rate remains a major obstacle to accurately distinguishing benign lesions from malignant nodules. In the National Lung Screening Trial (NLST), 96.4% of positive LDCT screening results were ultimately confirmed as false positives^[1]^, potentially leading to additional follow-up examinations and unnecessary invasive procedures. Since malignant pulmonary nodules may represent an early stage of lung cancer, and lung cancer continues to account for a substantial proportion of cancer-related mortality worldwide ^[2][3]^, the identification of reliable and minimally invasive biomarkers is important for improving the accuracy of pulmonary nodule assessment. By integrating plasma proteomic and metabolomic profiling with Mendelian randomization analysis, this study identified ADMA (NG,NG-dimethyl-L-arginine), CPB2, KLK11, SERPIND1, and BTD as potential biomarkers and further developed predictive models to provide new evidence for more accurate differential diagnosis of benign and malignant pulmonary nodules.

**Methods:** This study was based on blood samples from 89 patients with confirmed pulmonary nodules, using real clinical data. First, through proteomic and metabolomic differential analysis, differentially expressed proteins (p < 0.05, FC > 2 or FC < 0.5) and differentially expressed metabolites (p < 0.05, VIP > 1) were screened. Subsequently, publicly available GWAS data were combined with Mendelian randomization methods to intersect genetically supported candidate molecules with differential proteins and metabolites, obtaining more robust and reliable biomarkers. Thereafter, to further improve the reliability of candidate marker screening, this study used the GeneCards database to retrieve candidate metabolite-related genes and performed intersection analysis with candidate proteins, identifying candidate molecules. Subsequently, external transcriptomic validation of this candidate molecule was conducted through two independent GEO transcriptomic datasets. In addition, the study further explored the potential biological mechanisms of all the above candidate markers through KEGG pathway enrichment and Pearson correlation analysis, as well as construction of protein-protein interaction networks. Finally, candidate markers were integrated into six machine learning algorithms including random forest, XGBoost, and decision tree to construct pulmonary nodule diagnostic models, and model performance was evaluated after Z-score standardization.

**Results:** Comprehensive multi-omics differential analysis and Mendelian randomization analysis jointly identified four plasma proteins (CPB2, KLK11, SERPIND1, BTD) and one metabolite (NG,NG-dimethyl-L-arginine, ADMA) that can be used for the differentiation of benign and malignant pulmonary nodules. Functional annotation suggests that these candidate molecules are mainly involved in biological processes such as complement and coagulation cascades, amino acid metabolism, and nitric oxide pathways. The PPI network further showed that CPB2 and SERPIND1 cluster in the same functional module and participate in complement activation or coagulation regulation. Pearson correlation analysis further suggests a coordinated relationship between proteomics and metabolomics. Gene intersection analysis subsequently identified CPB2 as the key candidate molecule. External validation results showed that CPB2 expression was slightly higher in benign pulmonary nodules than in malignant pulmonary nodules in the peripheral blood dataset (GSE135304; P = 0.003, AUC = 0.575).Machine learning models constructed based on candidate markers all showed good performance; among them, logistic regression performed optimally, with a validation set AUC reaching 0.995 and a training set AUC of 1.000; random forest, XGBoost, SVM, and other models also achieved validation set AUC values > 0.98.

**Conclusions:** This study, based on multi-omics integration combined with Mendelian randomization and machine learning, identified candidate blood biomarkers with both genetic support and differential expression, and constructed high-performing diagnostic models for pulmonary nodule differentiation. This study not only provides new potential blood markers for precise diagnosis of benign and malignant pulmonary nodules, but also offers new research ideas for multi-omics data-driven early screening and precision diagnosis of lung cancer.

## Introduction

Lung cancer continues to impose a substantial global health burden and represents one of the major contributors to cancer-related mortality. Global cancer statistics estimated approximately 2.5 million newly diagnosed lung cancer cases in 2022, accounting for 12.4% of all newly diagnosed cancers, with nearly 1.8 million deaths attributed to this disease ^[2]^. Given that timely detection and intervention are closely associated with improved clinical outcomes, the identification of lung cancer at an early stage remains a critical objective. Pulmonary nodules are defined as localized lesions surrounded by lung parenchyma with a maximum diameter of 3 cm and can be further categorized as benign or malignant according to pathological evaluation. As malignant pulmonary nodules may represent early-stage lung cancer, accurate discrimination of nodule characteristics is essential for appropriate clinical decision-making ^[3]^. Current strategies for pulmonary nodule evaluation include imaging examination, liquid biopsy, molecular biomarker detection, and tissue biopsy ^[4]^. Although low-dose computed tomography (LDCT) has become the primary screening approach for pulmonary nodules, its limitations, particularly false-positive findings and insufficient accuracy in determining malignancy, remain important clinical concerns ^[1,5,6]^. Thus, the development of reliable and minimally invasive biomarkers may provide additional support for improving the diagnostic assessment of pulmonary nodules.

Blood represents a widely used source for candidate biomarkers in lung cancer screening because blood-based markers can reflect systemic physiological and pathological changes while offering advantages including convenient collection, minimal invasiveness, and good clinical applicability ^[7]^. Plasma metabolites are small molecular components involved in various biological processes, including cellular energy metabolism, immune regulation, and signal transduction, and their alterations may reflect disease-related metabolic changes ^[8]^. In cancer, metabolomic analysis has provided important insights into tumor-associated metabolic alterations and has shown potential value for early detection and monitoring of disease progression ^[9]^. Changes in upstream biological pathways can result in metabolic reprogramming, making the metabolome a valuable source for identifying potential biomarkers associated with disease phenotypes ^[10]^. Previous studies have reported that metabolites such as palmitic acid and heptadecanoic acid may contribute to lung cancer diagnosis ^[11]^.

Similarly, plasma proteins participate in a wide range of biological processes, including signal transduction, cell proliferation, and immune regulation, and abnormal protein expression patterns are closely associated with disease development ^[12]^. Previous studies have identified proteins such as MMP12 and KRT19 as potential markers for distinguishing malignant pulmonary nodules from benign lesions, while carcinoembryonic antigen and retinol-binding protein have also shown diagnostic value in lung cancer ^[13,14]^. However, individual omics approaches may provide only partial biological information. Therefore, integrating metabolomic and proteomic analyses may offer a more comprehensive understanding of disease-related molecular alterations and facilitate the identification of more reliable biomarkers ^[15]^.

Mendelian randomization (MR) is an analytical framework in genetic epidemiology that applies inherited genetic variants as instrumental variables to assess whether an observed association between an exposure and an outcome may reflect a causal relationship ^[16]^. In MR studies, single nucleotide polymorphisms (SNPs) derived from genome-wide association studies (GWAS) are commonly selected as genetic instruments, allowing causal effects to be estimated while reducing the potential influence of confounding factors and reverse causation ^[17,18]^. The rationale of MR is based on the principle that genetic variants are randomly distributed during parental inheritance, which provides a design concept partially analogous to random allocation in randomized controlled trials. In the present study, genetically predicted metabolite and protein levels were analyzed using MR to evaluate their potential causal relationships with pulmonary nodule malignancy risk. By integrating MR evidence with metabolomic and proteomic alterations, candidate molecules supported by both genetic associations and differential expression patterns were prioritized for biomarker identification and benign–malignant pulmonary nodule classification.

Therefore, we aimed to identify potential biomarkers for distinguishing benign and malignant pulmonary nodules by integrating multi-omics data with Mendelian randomization analysis. Differential analysis identified 68 proteins and 46 metabolites associated with pulmonary nodule malignancy. These candidates were further integrated with MR-based evidence, allowing the selection of four proteins and one metabolite that exhibited both differential expression patterns and potential causal associations. The selected biomarkers were subsequently incorporated into machine learning models, including random forest, extreme gradient boosting (XGBoost), decision tree, and other classification algorithms, for pulmonary nodule risk prediction. Among these models, logistic regression demonstrated the strongest discriminative performance, achieving an AUC of 0.995 in the validation cohort. Furthermore, cross-omics analysis combined with GeneCards-based annotation highlighted CPB2 as a key candidate molecule, which was further evaluated using independent GEO transcriptomic datasets. CPB2 expression showed significant differences between malignant and non-malignant samples in both blood and tissue datasets, supporting its potential biological relevance. Functional enrichment analysis, PPI network analysis, and protein–metabolite correlation analysis suggested that the identified biomarkers were mainly involved in processes related to coagulation regulation and amino acid metabolism. Collectively, these findings provide potential molecular evidence for improving the discrimination of benign and malignant pulmonary nodules.

## 2 Materials and Methods

### 2.1 Data Sources

#### 2.1.1 Metabolomics and Proteomics Data from Benign and Malignant Lung Nodules

##### 2.1.1.1 Sample Collection and Grouping

Ethical approval for the study was granted by the Ethics Committee of the Faculty of Basic Medicine, Henan University (No. 2023-009-01), and the research was carried out in accordance with the principles outlined in the Declaration of Helsinki. Before enrollment, written informed consent was obtained from all participants diagnosed with either benign or malignant lung nodules. The study included 89 participants in total, comprising 39 cases of benign lung nodules (BHL) and 50 cases of malignant lung nodules (MLH). Relevant baseline clinical information was collected and documented for each participant. Individuals were not eligible for inclusion if they had infectious or congenital diseases, psychiatric disorders, were pregnant or breastfeeding, or had cardiac arrhythmias or a history of other malignancies

##### 2.1.1.2 Extraction and Analysis of Metabolites

Following gradual thawing at 4 ° C, plasma samples underwent metabolite extraction with a pre-cooled methanol/acetonitrile/water mixture at a volume ratio of 2:2:1. The extraction mixture was first vortexed thoroughly, followed by low-temperature sonication for 30 min and incubation at −20 °C for an additional 10 min. The samples were subsequently centrifuged at 14,000 × g for 20 min at 4 °C, after which the resulting supernatants were collected and dried under vacuum. Each dried extract was then brought back into solution with 100 μL of acetonitrile/water (1:1, v/v), mixed thoroughly, and clarified by centrifugation at 14,000 × g for 15 min at 4 °C. The final supernatants were transferred for LC–MS analysis.

Chromatographic separation was carried out on HILIC columns coupled to either an Agilent 1290 Infinity LC UHPLC system or a Vanquish LC UHPLC system. For each run, 2 μL of sample was injected at a flow rate of 0.5 mL/min, with the column temperature maintained at 25 °C. Acetonitrile served as mobile phase B, whereas mobile phase A was composed of 25 mM ammonium acetate and 25 mM ammonia prepared in water. The initial composition was set at 95% B. At 7.0 and 8.0 min, the proportion of B was sequentially adjusted to 65% and 40%, respectively, and the latter composition was maintained through 9.0 min. The mobile phase was subsequently returned to 95% B at 9.1 min and held at this composition until 12.0 min.

For samples analyzed using the Agilent 1290 Infinity LC platform, mass spectrometric detection was performed with a TripleTOF 6600 time-of-flight mass spectrometer (AB SCIEX). Electrospray ionization (ESI) was employed for metabolite detection in both positive- and negative-ion modes. Samples processed on the Vanquish LC system were instead examined using an Orbitrap Exploris™ 480 mass spectrometer (Thermo Fisher Scientific), with otherwise identical bipolar ESI conditions.

##### 2.1.1.3 Extraction and Analysis of Plasma Proteins

Protein enrichment was initiated with 100 μL of plasma from each specimen using magnetic beads. Prior to sample loading, the beads were washed twice and subsequently allowed to interact with the plasma for 2 h. Magnetic separation was then performed to remove the non-bound fraction. The bead preparations were further subjected to five washing cycles with wash buffer, with gentle mixing for 5 min during each cycle.

Following enrichment, the proteins retained on the beads were subjected to enzymatic digestion with trypsin. The peptide-containing products obtained after digestion were dried under vacuum and subsequently purified using C18 cartridges. After desalting, the peptides were dissolved in 20 μL of 0.1% (v/v) formic acid. Their abundance was estimated from the absorbance measured at 280 nm (OD280). Immediately before LC – MS/MS acquisition, iRT calibration peptides were incorporated into each prepared sample.

##### 2.1.1.4 Chromatographic Separation and Mass Spectrometry Analysis

###### Chromatographic Separation

Peptide mixtures were resolved by nano-flow LC using a Vanquish Neo UHPLC system (Thermo Scientific, USA) equipped with a C18 analytical column. A linear gradient was applied for chromatographic elution, with water containing 0.1% formic acid serving as mobile phase A and 80% acetonitrile supplemented with 0.1% formic acid used as mobile phase B.

###### Mass Spectrometric Analysis

Following chromatographic separation, peptide ions were analyzed in DIA mode with an Orbitrap Astral mass spectrometer (Thermo Scientific, USA). The resulting ions were fragmented by higher-energy collisional dissociation (HCD), and mass spectra were acquired under positive-ion conditions.

#### 2.1.2 GWAS Data on Lung Cancer

OpenGWAS provided lung cancer GWAS summary statistics, including the UK Biobank dataset (ieu-b-4954) and the TRICL consortium dataset (ieu-a-987). The HG19/GRCh37 reference genome and populations with European ancestry served as the foundation for both datasets. The UK Biobank dataset contained 2,671 cases and 372,016 controls (n = 374,687) covering 11,078,115 SNPs, while TRICL contained 29,863 cases and 55,586 controls (n = 85,449) with 10,439,018 SNPs.

### 2.2 Data Analysis

#### 2.2.1 Differential Screening of Metabolites

Metabolomic measurements were acquired using two complementary mass spectrometric platforms, namely UHPLC – Q-TOF MS and UHPLC – Orbitrap Exploris™ 480 MS. For chromatographic separation, HILIC columns were coupled with either an Agilent 1290 Infinity LC UHPLC system or a Vanquish LC UHPLC system. Each analysis was performed with a 2 μL injection at a flow rate of 0.5 mL/min, while the column was maintained at 25 °C. The mobile-phase system consisted of 25 mM ammonium acetate and 25 mM ammonia prepared in water together with acetonitrile. Metabolite detection was performed by electrospray ionization in both positive- and negative-ion modes, whereas data acquired on the Q-TOF platform were collected using an information-dependent acquisition (IDA) strategy.

The raw mass spectrometric files were first converted to mzXML format with ProteoWizard. Subsequent preprocessing was conducted in XCMS, including chromatographic peak alignment, retention-time adjustment, and extraction of peak-area information. Prior to missing-value imputation, features showing more than 50% missing observations or a relative standard deviation (RSD) exceeding 50% were removed. The remaining missing entries were subsequently estimated using the k-nearest-neighbor (KNN) approach. Quality-control procedures were then applied to assess the processed dataset before downstream statistical analyses. Following differential metabolite screening based on VIP > 1 and P < 0.05, 46 metabolites were retained for subsequent analyses.

#### 2.2.2 Differential Screening of Plasma Proteins

Following chromatographic separation on a C18 analytical column, peptide samples were analyzed by nano-flow UHPLC coupled to an Orbitrap Astral mass spectrometer (Thermo Scientific, USA). The chromatographic mobile phases consisted of acetonitrile and formic-acid-containing water, and mass spectrometric acquisition was performed in DIA mode under positive-ion conditions.

DIA data processing was carried out with DIA-NN (version 1.8.1). For database searching and peptide identification, tryptic digestion was specified with a maximum allowance of one missed cleavage. Oxidation of methionine and N-terminal acetylation of proteins were treated as variable modifications, whereas cysteine carbamidomethylation was set as a fixed modification. Protein identifications were retained only when the false discovery rate (FDR) was below 1%. Differentially expressed proteins were subsequently determined according to predefined screening criteria and integrated with comparative proteomic findings and Mendelian randomization results to facilitate the selection of candidate biomarkers.

#### 2.2.3 Mendelian Randomization Analysis of Plasma Proteins and Metabolites

Mendelian Randomization Analysis

The potential causal effects of circulating proteins and plasma metabolites on lung cancer were investigated using Mendelian randomization (MR). In this framework, 4,907 plasma proteins and 19,951 circulating metabolites were considered exposure traits, whereas lung cancer served as the outcome. Genetic variants associated with the respective exposures were selected as instrumental variables (IVs) in accordance with the core assumptions of MR. To minimize the influence of weak genetic instruments, only independent variants with an F statistic exceeding 10 were retained for subsequent analyses.

Lung cancer GWAS summary statistics were obtained from two independent resources, namely the TRICL consortium (ieu-a-987) and the UK Biobank (ieu-b-4954). The inverse variance-weighted (IVW) approach was adopted as the primary method for estimating causal associations, while MR-Egger, weighted median, simple mode, and weighted mode analyses were performed as complementary methods. Potential horizontal pleiotropy was evaluated using the MR-Egger intercept. In addition, leave-one-out analysis was conducted to examine whether individual genetic instruments exerted a disproportionate influence on the overall findings. The MR results were further illustrated using scatter plots, forest plots, funnel plots, and leave-one-out plots.

### 2.3 Correlation Analysis Between Differential Proteins and Metabolites

Pearson correlation analysis was performed using R software to evaluate the associations between differential proteins and metabolites. For each protein–metabolite pair, correlation coefficients (r) were calculated to determine the direction and strength of the association, and corresponding P values were obtained to assess statistical significance. The correlation results were summarized as a correlation matrix and visualized using heatmap plots. Associations with a two-sided P value < 0.05 were considered statistically significant.

### 2.4 Protein-Protein Interaction Network Construction and Topological Analysis

Protein–protein interaction (PPI) analysis was performed to explore the potential interaction relationships among the identified differential proteins. The 68 differentially expressed proteins were submitted to the STRING database for network construction, with the interaction confidence score restricted to ≥0.7. Proteins without available interaction evidence were removed, and the resulting network was retained for subsequent topological analysis.

The PPI network was imported into Cytoscape for visualization and further analysis. Hub proteins were prioritized using the cytoHubba plugin based on the Maximum Clique Centrality (MCC) method. In addition, densely connected regions within the network were identified using the MCODE plugin to explore potential functional modules.

### 2.5 GO and KEGG-Based Functional Enrichment Analysis

Functional enrichment analysis was conducted to investigate the biological functions associated with the identified differential molecules. For differentially expressed proteins, the corresponding gene symbols were annotated and subjected to Gene Ontology (GO) and Kyoto Encyclopedia of Genes and Genomes (KEGG) pathway enrichment analysis using the clusterProfiler package in R. Additional enrichment analysis of protein-related candidates was performed using the Metascape platform for complementary functional interpretation.

For differential metabolites, pathway enrichment analysis was carried out using the MetaboAnalyst platform. The enriched GO terms and pathways were summarized and visualized using bar plots and bubble plots, and the top 20 enriched categories were presented.

### 2.6 Machine Learning Diagnostic Model Construction

To evaluate the diagnostic potential of the selected biomarkers, machine learning models were developed for classification of benign and malignant pulmonary nodules. The modeling dataset consisted of 89 samples, including 39 BPN cases and 50 MPN cases. Four candidate proteins and one metabolite were used as input features. Before model training, all variables were normalized using Z-score transformation, and samples were randomly assigned to training and validation cohorts according to a 7:3 stratified split.

Model development was performed within the R tidymodels framework using six supervised learning algorithms: Random Forest, Support Vector Machine (SVM), Decision Tree, Extreme Gradient Boosting (XGBoost), Logistic Regression, and Least Absolute Shrinkage and Selection Operator (LASSO) regression. Five-fold cross-validation was applied during the training process for model evaluation and hyperparameter tuning. Model performance was assessed based on receiver operating characteristic (ROC) curve analysis, area under the curve (AUC), and confusion matrix-based classification metrics.

### 2.7 Retrieval of Genes Associated with Candidate Metabolites and Screening of Candidate Markers

GeneCards is a human gene database that integrates multiple bioinformatics resources, providing annotation information on gene function, biological pathways, disease associations, and related literature. Therefore, GeneCards is a valuable tool in biomedical research.This study used the GeneCards database to retrieve genes associated with candidate metabolites and performed intersection analysis with candidate differentially expressed proteins screened by proteomics, identifying CPB2 as a candidate validation gene.

To validate the expression characteristics and diagnostic potential of CPB2, we further performed external validation using the GEO database. The GEO database is built and maintained by the National Center for Biotechnology Information (NCBI) in the United States and is a widely used public gene expression database. An independent cohort, the whole-blood-derived pulmonary nodule dataset GSE135304, was selected to validate the expression characteristics and diagnostic potential of CPB2. GSE135304 comprised a total of 712 whole-blood samples, including malignant nodules, benign nodules, and non-nodule control subjects; only the benign nodule and malignant nodule groups were retained for comparative analysis in the present study.The expression matrix and corresponding annotation files of the dataset were downloaded, and probe IDs were matched with gene names using platform annotation information. When multiple probes were annotated to the same gene, the probe exhibiting the highest mean expression intensity across all samples was retained as the representative probe for subsequent gene expression analysis.Simultaneously, whether the original matrix had undergone log2 correction was checked; unstandardized data were uniformly subjected to log2(x+1) transformation, and CPB2 expression values were then extracted. Differences in CPB2 expression levels between groups were assessed using the Wilcoxon rank-sum test, and the expression patterns were subsequently visualized through box plot analysis.To evaluate the diagnostic performance of CPB2, we used ROC curve analysis to assess its discriminatory ability and calculated AUC values and 95% confidence intervals. The optimal diagnostic threshold was determined by the Youden index. Statistical analyses and figure generation were conducted using R software. All statistical analyses were conducted using two-tailed tests, with statistical significance defined as a P value below 0.05.

### 2.8 Immune Infiltration

Immune-cell infiltration in lung cancer tissues was characterized with CIBERSORT using the LM22 leukocyte signature matrix as the reference. Based on the GSE135304 dataset, the proportions of 22 immune cell populations were inferred for each sample. To improve the reliability of the deconvolution results, the CIBERSORT procedure was performed with 1,000 permutations. The resulting immune-cell profiles were subsequently displayed through immune composition plots, infiltration heatmaps, and correlation heatmaps.

For the analysis of CPB2-associated immune characteristics, samples in GSE135304 were divided into high- and low-expression groups according to the median CPB2 expression level. Differences in the estimated abundance of the 22 immune cell populations between these two groups were examined using the Wilcoxon rank-sum test, with P values adjusted for multiple comparisons by the Benjamini– Hochberg (BH) procedure. Spearman rank correlation analysis was additionally performed to characterize the relationships among different immune cell populations and to assess the association between CPB2 expression and the immune infiltration landscape of lung cancer.

## Result

### 3.1 Clinical characteristics and baseline information of the study population

Missing values were addressed by median imputation applied separately within the benign and malignant groups to limit bias from incomplete data and preserve the integrity of downstream analyses. Seven individuals with benign pulmonary nodules were subsequently excluded because nodule size data were unavailable. The final cohort comprised 82 participants: 32 with benign nodules and 50 with malignant nodules.

The baseline clinical and demographic characteristics of patients from the two groups are summarized in Table 1. Statistical analysis revealed no significant differences between the groups in age, sex, BMI, nodule diameter, hypertension, diabetes, smoking history, alcohol consumption, or laboratory markers, including AFP, CEA, CA125, CA19-9, ferritin, SCC-Ag, D-dimer, blood glucose, total cholesterol, triglycerides, HDL-C, ALT, and AST (all P > 0.05)

**Table 1.** Clinical and demographic characteristics of patients with benign and malignant pulmonary nodules.

| Variable | Overall (N = 82) | Benign (N = 32) | Malignant (N = 50) | P value |
|---|---|---|---|---|
| Sex |  |  |  | 0.225 |
| Male | 38 (46.3%) | 18 (56.2%) | 20 (40.0%) |  |
| Female | 44 (53.7%) | 14 (43.8%) | 30 (60.0%) |  |
| Age (years) | 63.00(56.00, 70.75) | 64.00(56.00, 73.00) | 63.00(56.00, 69.75) | 0.449 |
| BMI (kg/m<sup>2</sup>) | 23.67(21.45, 25.74) | 22.56(21.22, 25.38) | 24.24(21.46, 25.74) | 0.316 |
| Nodule size (cm) | 1.25 (0.90, 1.80) | 1.10 (0.80, 1.60) | 1.30 (1.10, 1.90) | 0.138 |
| Hypertension |  |  |  | >0.999 |
| No | 49 (59.8%) | 19 (59.4%) | 30 (60.0%) |  |
| Yes | 33 (40.2%) | 13 (40.6%) | 20 (40.0%) |  |
| Diabetes mellitus |  |  |  | 0.197 |
| No | 66 (80.5%) | 23 (71.9%) | 43 (86.0%) |  |
| Yes | 16 (19.5%) | 9 (28.1%) | 7 (14.0%) |  |
| Smoking history |  |  |  | 0.640 |
| No | 60 (73.2%) | 22 (68.8%) | 38 (76.0%) |  |
| Yes | 22 (26.8%) | 10 (31.2%) | 12 (24.0%) |  |
| Alcohol consumption |  |  |  | >0.999 |
| No | 70 (85.4%) | 27 (84.4%) | 43 (86.0%) |  |
| Yes | 12 (14.6%) | 5 (15.6%) | 7 (14.0%) |  |
| AFP (ng/mL) | 2.54 (1.90, 3.53) | 2.53 (1.81, 3.11) | 2.54 (2.00, 3.58) | 0.628 |
| CEA (ng/mL) | 2.91 (1.96, 3.57) | 2.93 (1.98, 3.36) | 2.90 (1.91, 3.80) | 0.902 |
| CA125 (U/mL) | 10.00 (6.90, 13.23) | 9.60 (7.40, 12.45) | 10.10 (6.90, 13.38) | 0.887 |
| CA19-9 (U/mL) | 6.64 (3.96, 11.51) | 4.50 (2.81, 11.22) | 6.70 (4.45, 13.78) | 0.120 |
| Ferritin (ng/mL) | 153.12 (109.18, 299.92) | 161.46 (109.78, 279.90) | 153.12 (110.93, 299.92) | 0.917 |
| SCC-Ag (ng/mL) | 0.70 (0.60, 1.00) | 0.80 (0.60, 1.00) | 0.70 (0.52, 0.99) | 0.362 |
| D-dimer (mg/L) | 0.55 (0.29, 1.26) | 0.81 (0.33, 1.33) | 0.50 (0.26, 1.02) | 0.117 |
| Glucose (mmol/L) | 5.10 (4.63, 6.04) | 5.22 (4.64, 6.70) | 5.00 (4.63, 5.79) | 0.144 |
| Total cholesterol (mmol/L) | 4.76 (4.06, 5.66) | 5.10 (4.28, 5.74) | 4.66 (3.95, 5.36) | 0.147 |
| Triglycerides (mmol/L) | 1.31 (1.00, 1.85) | 1.43 (0.84, 1.89) | 1.30 (1.04, 1.79) | 0.714 |
| HDL-C (mmol/L) | 1.15 (1.03, 1.32) | 1.18 (0.98, 1.40) | 1.14 (1.06, 1.30) | 0.924 |
| ALT (U/L) | 16.50(12.00, 22.00) | 15.50(12.00, 26.75) | 17.00(13.00, 22.00) | 0.849 |
| AST (U/L) | 20.00(19.00, 24.75) | 23.00(18.00, 26.75) | 20.00(20.00, 21.00) | 0.076 |

Categorical variables were presented as frequencies and percentages [n (%)], while continuous variables were expressed as medians accompanied by interquartile ranges [M (Q1, Q3)]. For comparisons between the benign and malignant nodule groups, the Mann–Whitney U test was applied to continuous variables that did not follow a normal distribution. Categorical variables were assessed using either the Pearson χ² test or Fisher’s exact test according to the characteristics of the dataset. All statistical analyses were conducted using two-sided tests, and P values < 0.05 were considered statistically significant.

### 3.2 Metabolomics: Mendelian Randomization Analysis and Differential Metabolite Analysis

#### 3.2.1 Mendelian Randomization Analysis to Identify Plasma Metabolites with Potential Causal Associations with Lung Cancer

We used the lung cancer GWAS dataset (ieu-a-987) from the IEU as a source of genetic instruments and conducted Mendelian randomization analyses with plasma metabolites as exposures and lung cancer. Five MR approaches,including Inverse Variance Weighted, MR-Egger, Weighted Median, Simple Mode, and Weighted Mode, were applied to analyze plasma metabolites, and the corresponding P values were obtained (Fig. 2A), indicating potential associations between different metabolites and lung cancer risk. In the IVW analysis, P < 0.05 was considered as the criterion for identifying significant associations between exposures and outcomes. The results were further screened according to the consistency of OR directions across all five MR methods to minimize false-positive results caused by multiple testing and enhance the robustness of the findings. Finally, 65 plasma metabolites were identified (Fig. 2B).

**Figure 1.**
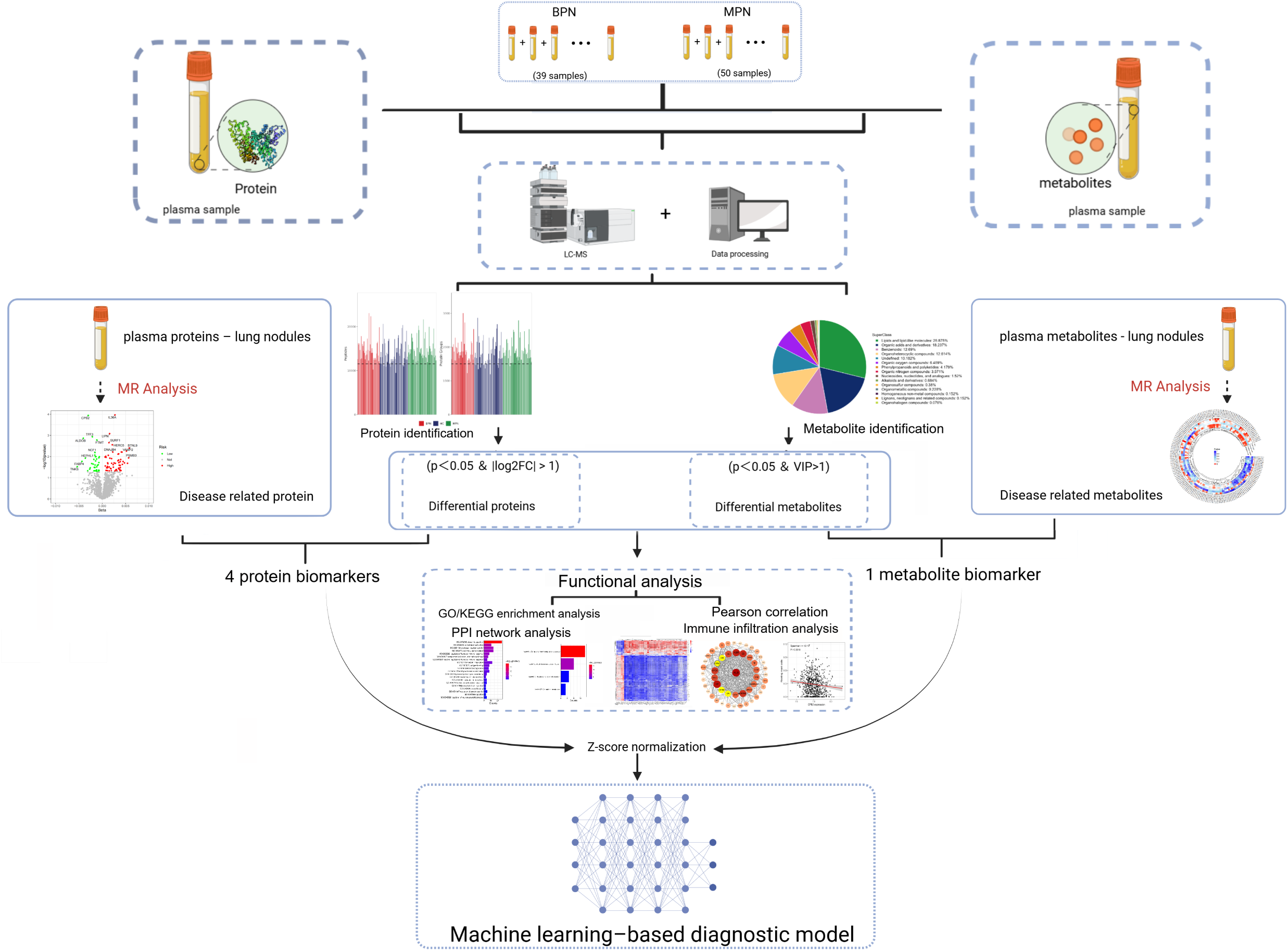
Flowchart This study combined proteomics, metabolomics, and Mendelian randomization to screen candidate biomarkers, and further validated their diagnostic value through functional analysis and machine learning.

**Figure 2.**
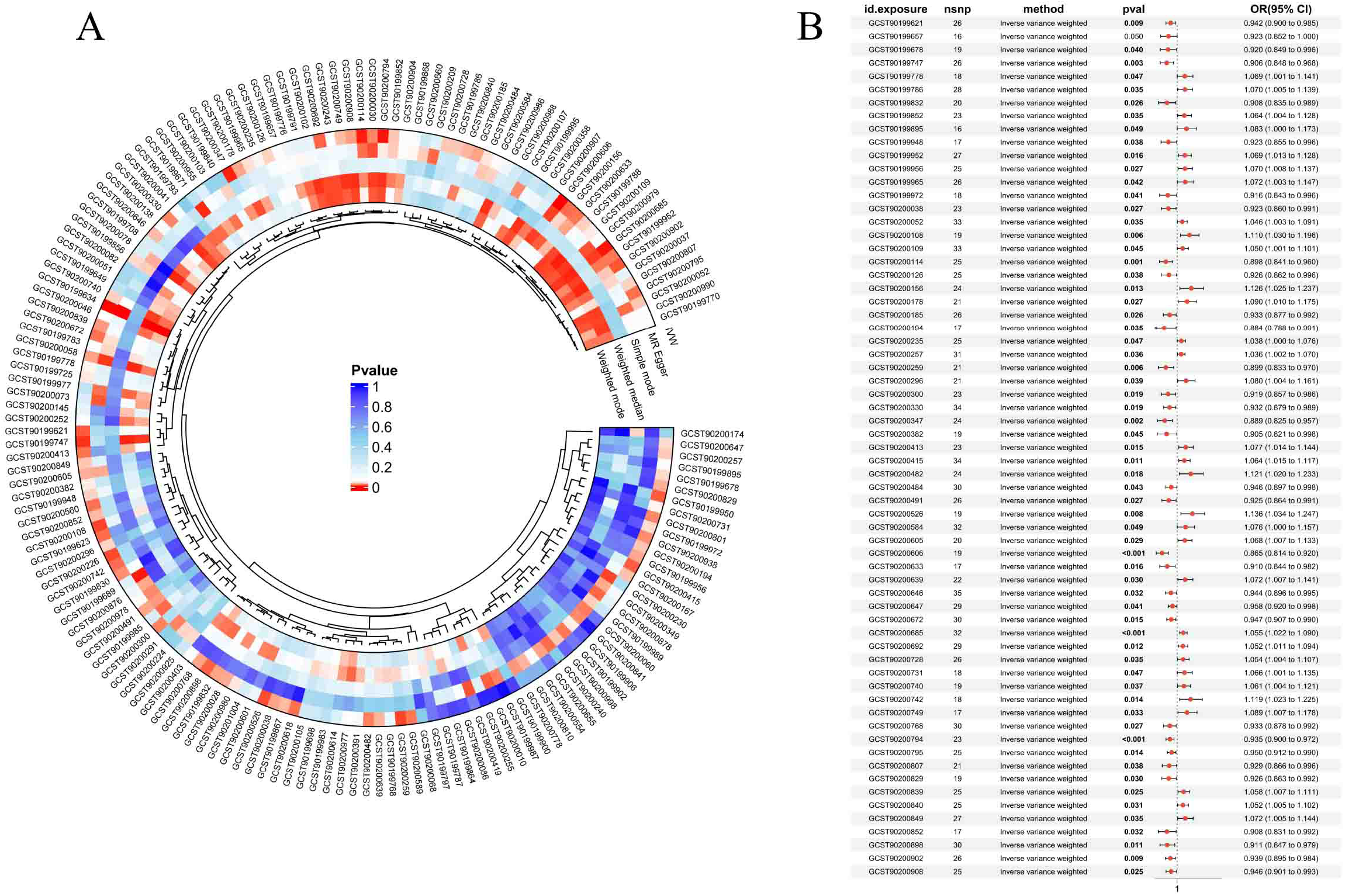
Mendelian randomization analysis of plasma metabolites linked to lung cancer risk.(A) The circular plot presents the 65 plasma metabolites identified through five MR approaches, including Inverse Variance Weighted, MR-Egger, Weighted Median, Simple Mode, and Weighted Mode. (B) The forest plot displays the IVW-derived P-values of the identified plasma metabolites.

#### 3.2.2 Metabolomic Profiling Reveals Differential Metabolites and Potential Biomarkers for Distinguishing Benign and Malignant Pulmonary Nodules

Metabolomic profiling was performed to screen metabolites exhibiting differential abundance between benign pulmonary nodules and malignant pulmonary nodules. Based on the criteria of VIP > 1 and P < 0.05, 46 differential metabolites were identified, as illustrated in the volcano plot (Fig. 3A). Subsequent intersection analysis between the metabolites prioritized by Mendelian randomization and those detected by metabolomic comparison revealed that NG,NG-dimethyl-L-arginine (asymmetric dimethylarginine, ADMA) was the only metabolite consistently identified by both approaches and was considered a potential biomarker for malignant pulmonary nodules (Fig. 3B).

**Figure 3.**
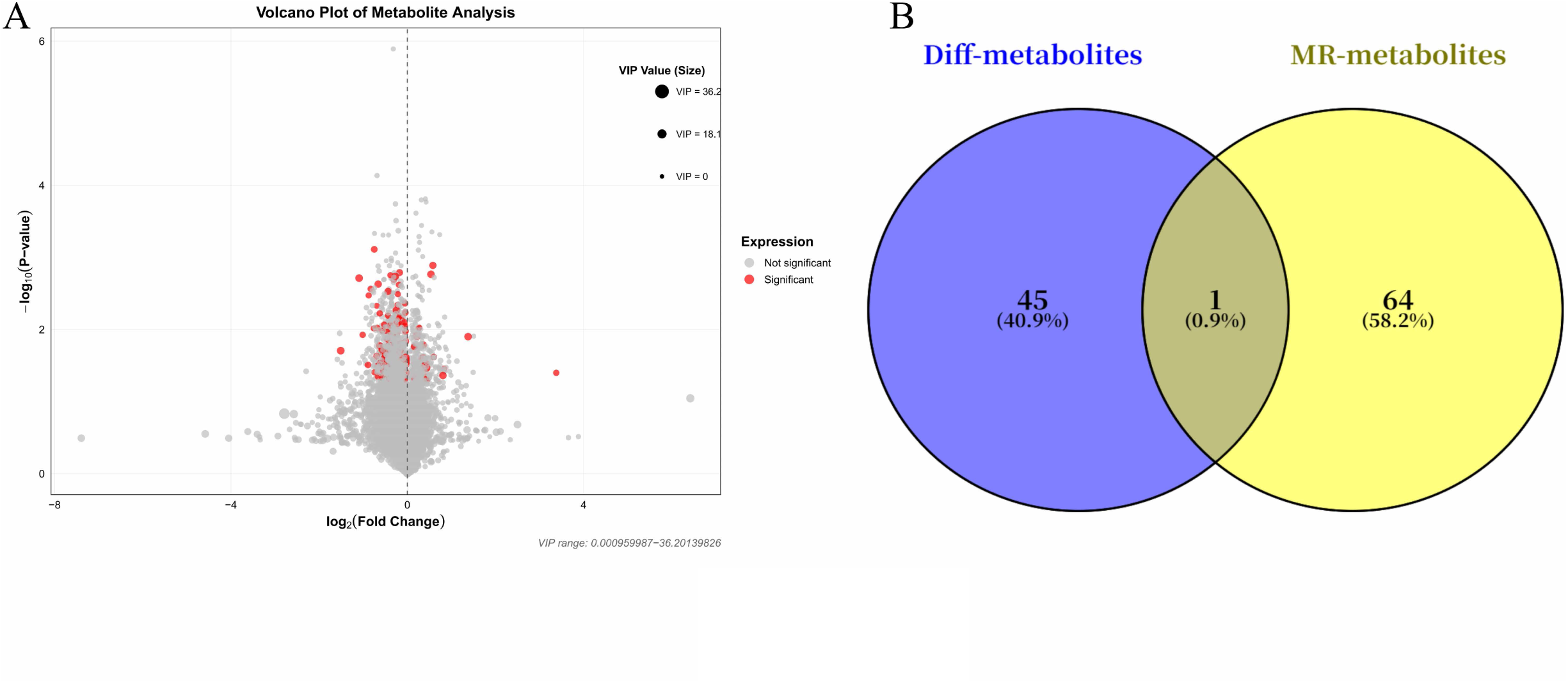
Identification of differential metabolites and intersection analysis in metabolomics. (A) Volcano plot illustrating the 46 metabolites showing differential metabolites between benign and malignant pulmonary nodules. (B) Venn diagram illustrating the shared elements among MR-prioritized metabolites and metabolomics-derived differential metabolites, identifying a candidate metabolite potentially associated with disease progression and serving as a potential therapeutic target.

#### 3.2.3 Validation of Candidate Metabolites and Evaluation of Their Diagnostic Value

To investigate the potential diagnostic value of NG,NG-dimethyl-L-arginine (ADMA) for distinguishing malignant pulmonary nodules, we integrated Mendelian randomization and metabolomic analyses to explore its association with malignant pulmonary nodules. Violin and box-and-whisker plots demonstrated that ADMA levels were significantly higher in the benign pulmonary nodule (BPN) group compared with the malignant pulmonary nodule (MPN) group (P = 0.033, Fig. 4A–B). The BPN group showed higher median ADMA levels and a wider interquartile range, suggesting its potential in differentiating benign from malignant pulmonary nodules (Fig. 4C).The ROC curve demonstrated an area under the curve (AUC) of 0.623 (95% CI: 0.498– 0.747),indicating that NG,NG-dimethyl-L-arginine has good discriminatory ability for malignant pulmonary nodules.

**Figure 4.**
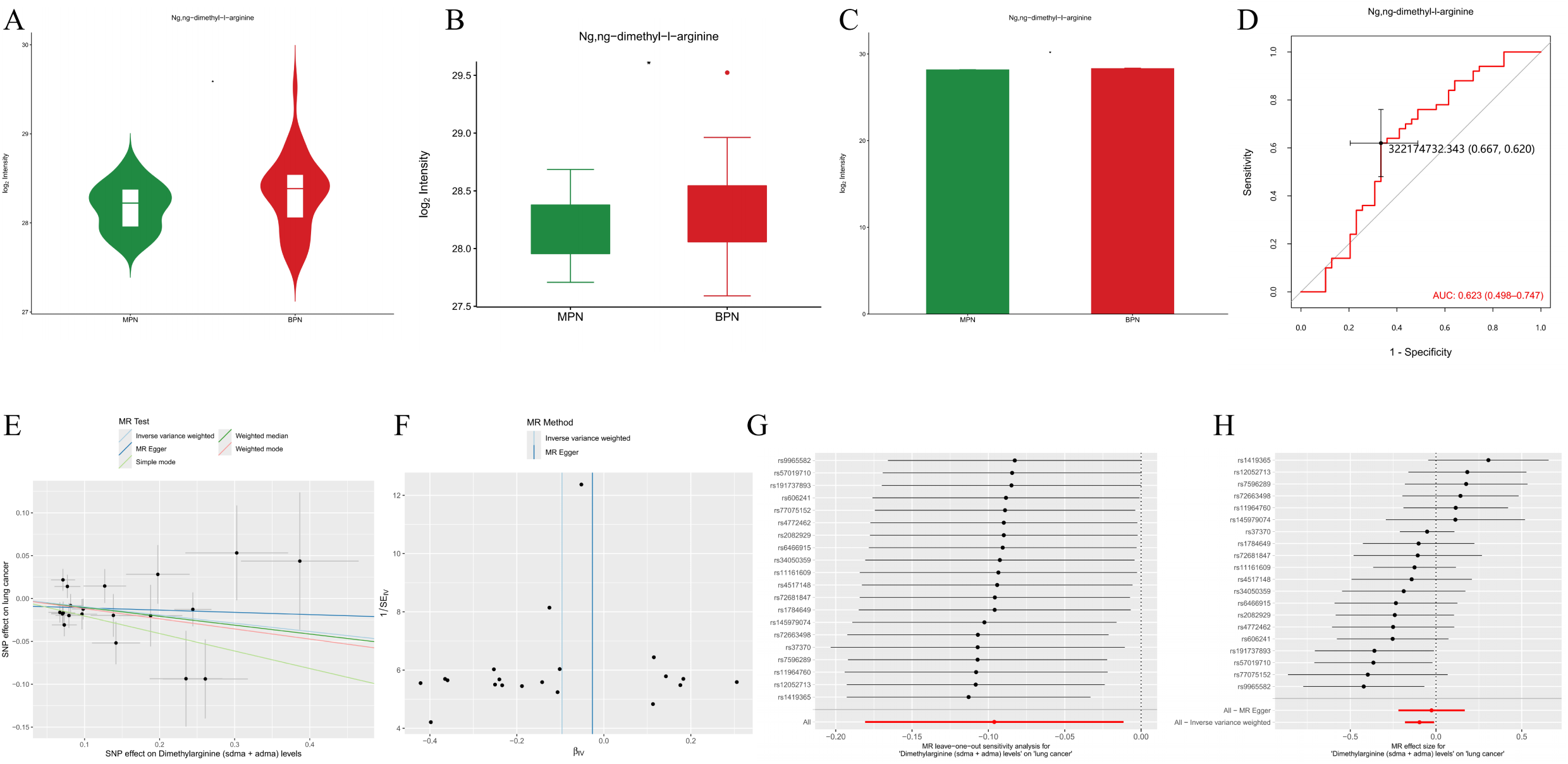
Diagnostic evaluation and Mendelian randomization analysis of NG,NG-dimethyl-L-arginine (ADMA). (A) Violin plot showing the distribution of ADMA levels between benign and malignant pulmonary nodule groups. (B) Box-and-whisker plot illustrating differences in ADMA concentrations between the two groups. (C) Bar plot displaying ADMA abundance in benign and malignant pulmonary nodules. (D) ROC curve analysis assessing the ability of ADMA to discriminate malignant pulmonary nodules. (E) MR scatter plot depicting the causal relationship between genetically predicted dimethylarginine levels and lung cancer susceptibility.(F) MR funnel plot evaluating the potential horizontal pleiotropy of genetic instruments. (G) Leave-one-out sensitivity analysis demonstrating the stability of the causal estimate between dimethylarginine levels and lung cancer risk. (H) MR forest plot showing the causal effect estimates of dimethylarginine on lung cancer risk.

To assess whether genetically predicted dimethylarginine levels are causally associated with lung cancer susceptibility, we performed Mendelian randomization with SNPs associated with dimethylarginine concentrations as instrumental variables. The MR results supported a causal relationship between dimethylarginine levels and lung cancer risk (Fig. 4E–H). Most SNPs exhibited consistent effect directions on the scatter plot, and IVW regression indicated an inverse relationship between dimethylarginine levels and lung cancer susceptibility(Fig. 4E). The funnel plot showed an approximately symmetrical distribution of genetic instruments, arguing against obvious directional pleiotropy (Fig. 4F). Leave-one-out sensitivity analysis showed that the overall causal estimate remained stable after sequential removal of individual SNPs, so the findings were not driven by a single genetic variant (Fig. 4G). The forest plot illustrated the protective association between increased dimethylarginine levels and lung cancer risk (Fig. 4H).

### 3.3 Proteomics: Mendelian Randomization Analysis and Differential Protein Analysis

#### 3.3.1 Mendelian Randomization Analysis to Identify Plasma Proteins with Potential Causal Associations with Lung Cancer

We took the lung cancer GWAS dataset (ieu-b-4954) from the IEU database as the outcome and selected genetic variants linked to plasma proteins as instrumental variables, aiming to test whether 4,907 plasma proteins might exert causal effects on lung cancer risk. Five complementary MR approaches, including inverse variance weighted (IVW), MR-Egger regression, weighted median, simple mode, and weighted mode analyses, were performed to evaluate the consistency of the estimated effects and determine whether genetically predicted protein levels were associated with lung cancer susceptibility.We set the significance threshold at P < 0.05 for IVW. As an extra filter against false positives from multiple testing, we retained only those proteins for which all five methods yielded ORs in the same direction. This filtering step identified 96 plasma proteins with potential links to lung cancer (Fig. 5A)

**Figure 5.**
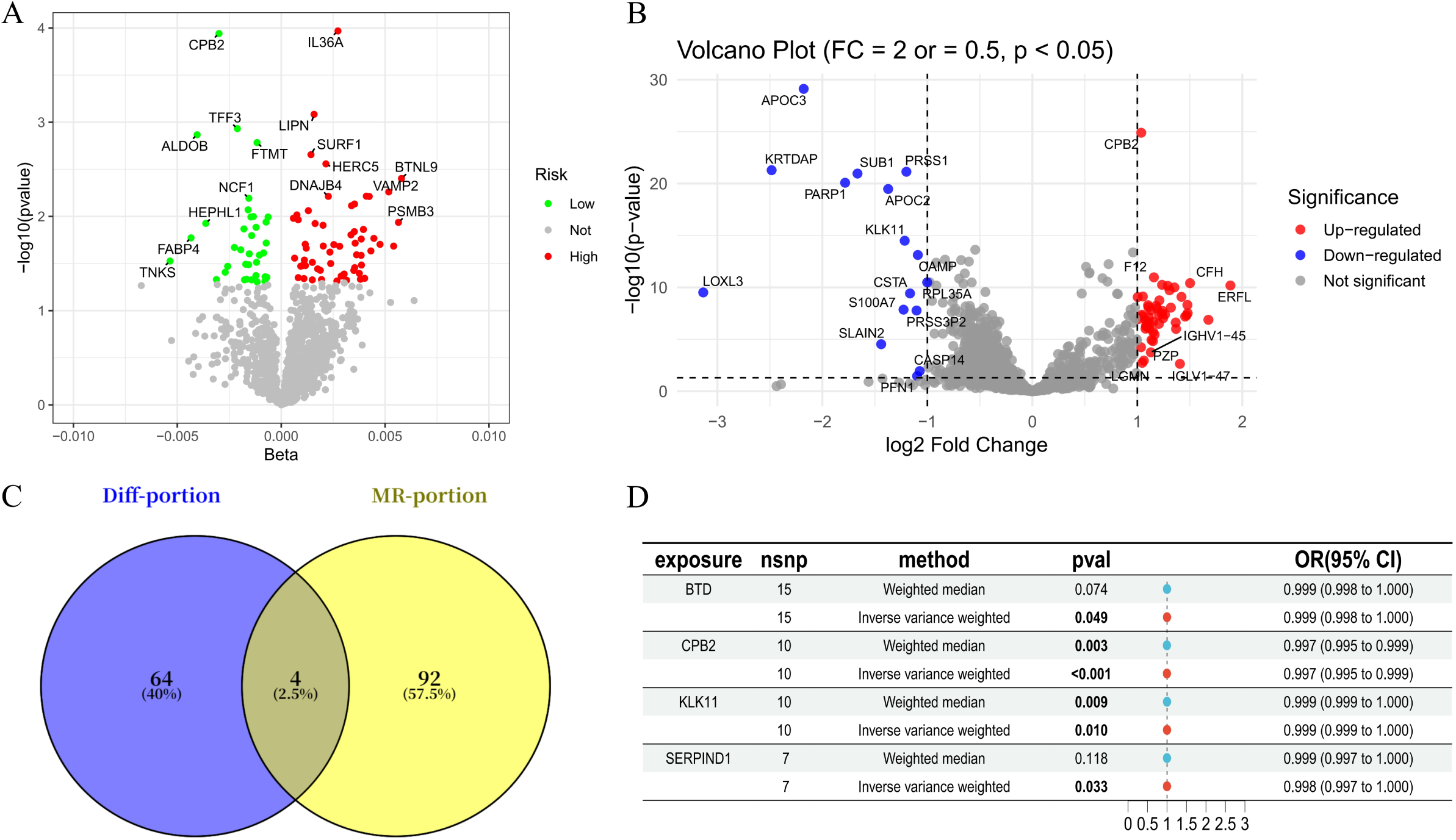
Summary of Differentially Expressed Proteins and Mendelian Analysis Results (A) A volcano plot showing the 96 Mendelian proteins identified through Mendelian randomization analysis; (B) A volcano plot showing the 68 differentially expressed proteins identified; (C) Results of the intersection analysis between differentially expressed proteins and Mendelian proteins, yielding a total of 4 potential candidate biomarkers for distinguishing benign from malignant pulmonary nodules; (D) The forest plot displays the OR values and P-values for the four candidate proteins analyzed using the IVW and weighted median methods

##### .3.3.2 Identification of Differentially Expressed Proteins and Screening for Candidate Biomarkers Based on Proteomics

On the proteomic side, we carried out plasma proteomic profiling to pinpoint proteins that were actually differentially expressed between benign and malignant pulmonary nodules. Volcano plots, Venn diagrams, forest plots, box plots, and ROC curves were used for this comparison. Based on the thresholds of P < 0.05 and fold change > 2 or < 0.5, 68 differentially expressed proteins were identified (summarized in Fig. 5B).Overlapping the MR-derived 96 proteins with the 68 from the proteomic screen revealed four candidates: CPB2, KLK11, SERPIND1, and BTD (Fig. 5C). IVW analysis showed that all four were significantly associated with lung cancer risk (Fig. 5D). Weighted median analysis confirmed this pattern for CPB2, KLK11, and SERPIND1; for BTD, the association fell just short of significance (P = 0.074), though its effect direction remained aligned with the IVW estimate. Taken together, these four proteins emerge as promising biomarker candidates that warrant further evaluation in the context of malignant nodule identification.

#### 3.3.3 Validation of Candidate Protein Expression and Evaluation of Their Diagnostic Value

The distribution patterns of the four candidate proteins were visualized using box plots. CPB2, SERPIND1, and BTD exhibited significantly reduced expression levels in the BPN group compared with those in the MPN group (Fig. 6A, C, D), whereas KLK11 showed an opposite pattern, with higher abundance in the BPN group (Fig. 6B).

**Figure 6:**
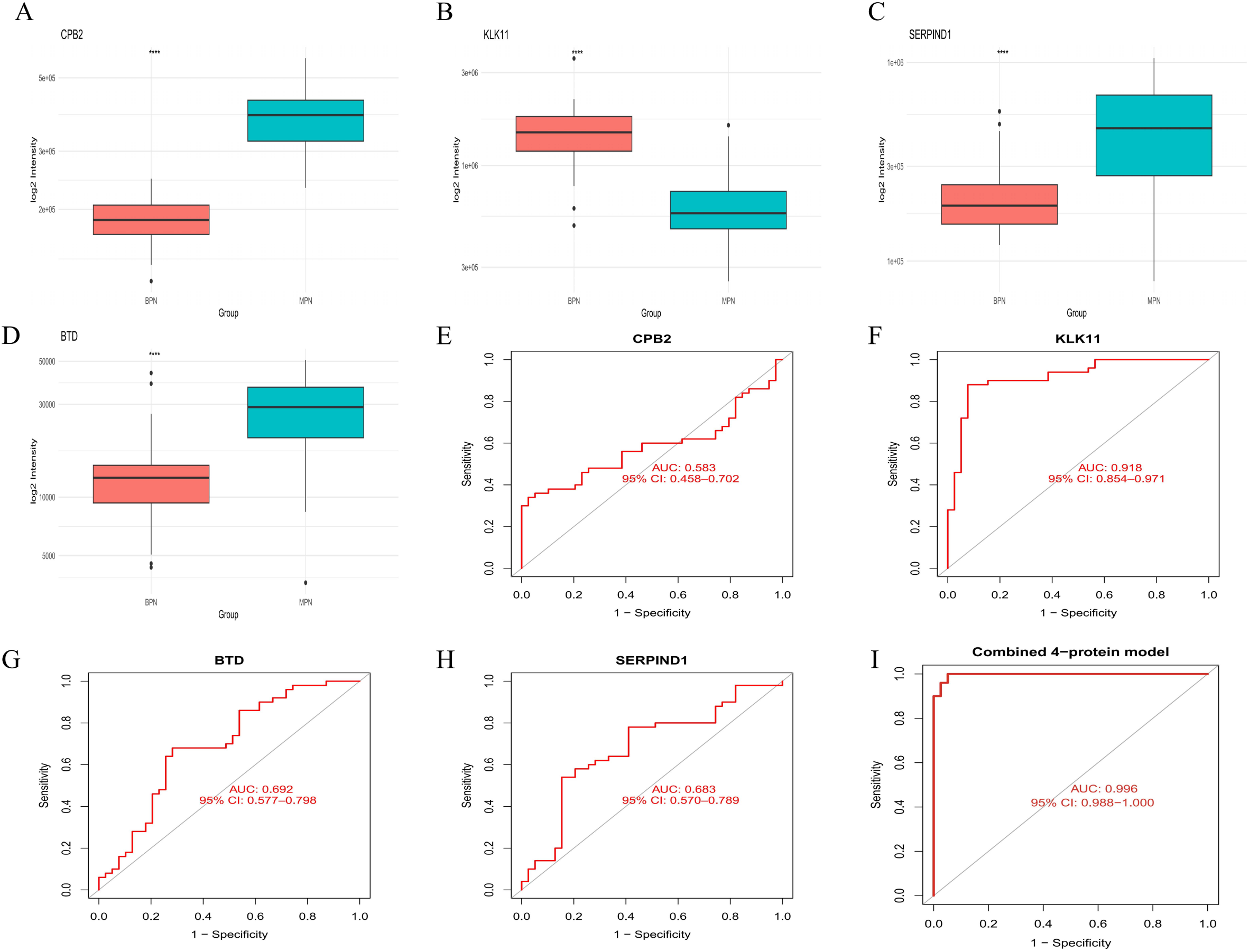
Differences in Protein Expression and Reliability in Predicting Malignant Lung Nodules. A–D: Box plots illustrating the distribution of CPB2, KLK11, SERPIND1, and BTD levels in benign pulmonary nodules and malignant pulmonary nodules. E–I: ROC curves for the prediction of malignant lung nodule risk using CPB2, KLK11, SERPIND1, BTD, and a combination of the four proteins, demonstrating that the model performance is statistically significant and reliable. * indicates the level of statistical significance: *p < 0.05, **p < 0.01, ***p < 0.001.

To confirm the expression patterns and diagnostic potential of the selected candidate proteins in malignant pulmonary nodules, proteomic data were analyzed to compare the abundance of CPB2, KLK11, SERPIND1, and BTD between benign and malignant groups. The diagnostic performance of each protein individually and of the four proteins in combination assessed through receiver operating characteristic (ROC) curve analysis. The corresponding AUC values for CPB2, KLK11, BTD and SERPIND1 were 0.583 (95% CI: 0.458–0.702), 0.918 (95% CI: 0.854–0.971), 0.692 (95% CI: 0.577–0.798) and 0.683 (95% CI: 0.570–0.789), respectively (Fig. 6E–H).The corresponding AUC values for the four-protein combined diagnostic test was 0.995 (95% CI: 0.986–1).

Collectively, the identified four proteins showed potential value as biomarker candidates for the classification of benign and malignant pulmonary nodules.

The MR sensitivity analyses, including scatter plots, funnel plots, leave-one-out analyses, and forest plots, are presented in Supplementary Fig. S1A–P. The consistency observed across multiple sensitivity analyses further supported the robustness of the MR findings. In addition, MR analysis indicated that genetically predicted levels of CPB2, KLK11, SERPIND1, and BTD were potentially associated with malignant pulmonary nodule risk. The consistency of the causal inferences was evaluated through multiple sensitivity analyses, including scatter plots, forest plots, and leave-one-out analyses, all of which demonstrated the robustness of the MR estimates.

### 3.4 Protein–Protein Interaction Network Construction and Functional Analysis Based on Differentially Expressed Proteins

To characterize the potential interactions among the identified differentially expressed proteins, a PPI network was constructed based on the STRING database.The 68 plasma proteins screened from proteomic analysis were uploaded to STRING, with the interaction confidence score set above 0.7 to retain high-confidence protein interactions. Among these proteins, 51 with available interaction information were incorporated into the final network, resulting in a connected PPI network (Fig. 7A). These findings indicate that extensive interactions exist among the differential proteins.

**Figure 7:**
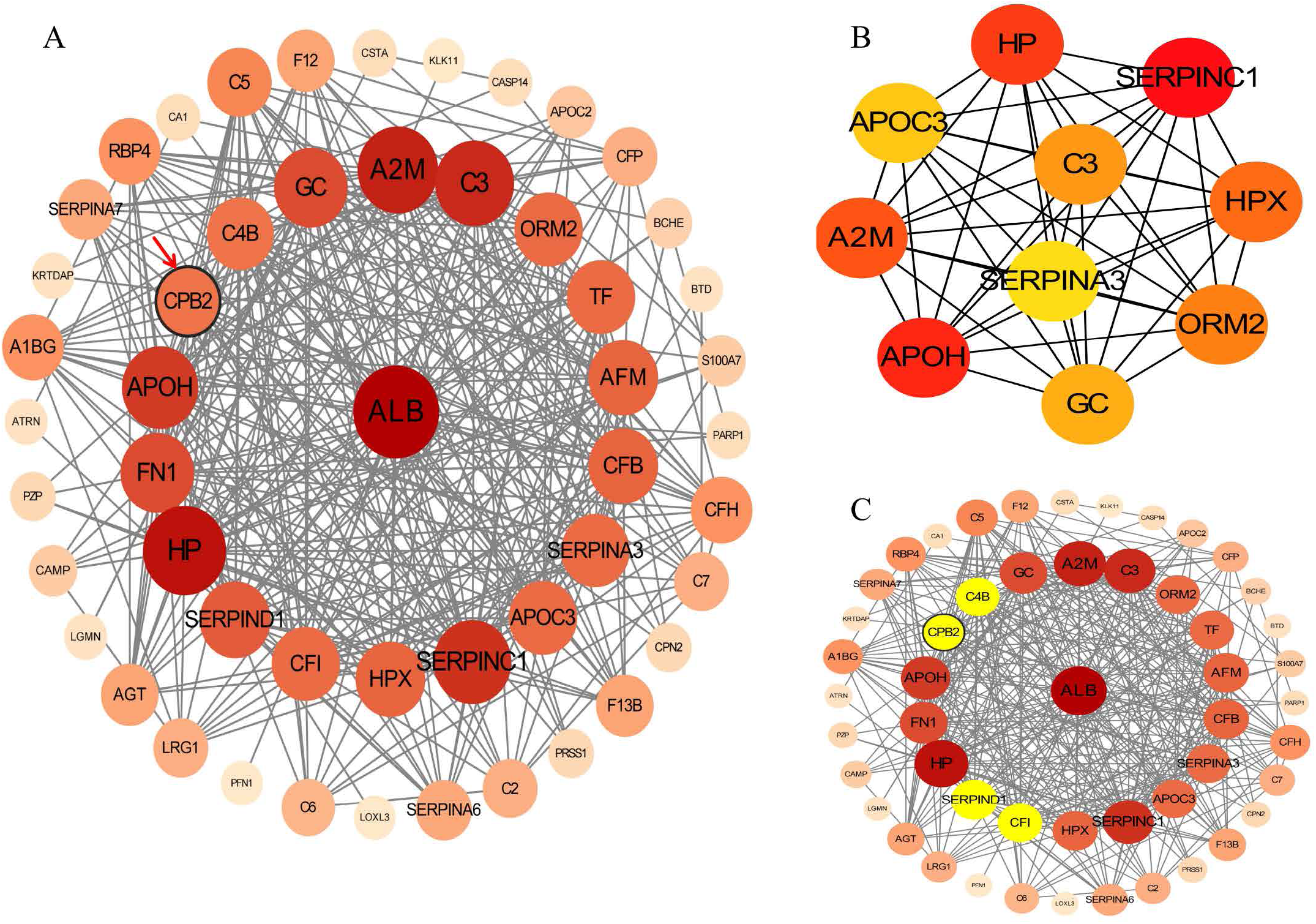
Construction and analysis of the PPI network and identification of key modules among differential proteins.(A) PPI network constructed based on the STRING database with a confidence score ≥ 0.7.. Node size and color represent protein connectivity (degree), with larger and darker nodes indicating higher degree values. (B) The top 10 hub proteins ranked by the Maximum Clique Centrality (MCC) method using the cytoHubba plugin. (C) Functional module detected by the MCODE plugin, including CPB2, SERPIND1, CFI, and C4B.

Hub proteins within the PPI network were further prioritized using the cytoHubba plugin implemented in Cytoscape, with the Maximum Clique Centrality (MCC) method applied for ranking. The ten highest-ranked hub proteins included SERPINC1, APOH, HP, A2M, HPX, ORM2, C3, GC, APOC3, and SERPINA3 (Fig. 7B). These hub proteins were mainly associated with biological functions related to complement activation, coagulation regulation, acute inflammatory responses, and lipid metabolism.

In addition, network module detection was conducted using the MCODE plugin, resulting in the identification of three highly interconnected functional clusters. Module 3 consisted of four proteins, including CPB2, SERPIND1, CFI, and C4B (Fig. 7C). Among these proteins, CPB2 and SERPIND1 were also identified as candidate biomarkers through the integration of Mendelian randomization and differential protein analyses. Proteins within this module were primarily associated with complement activation and the regulation of complement and coagulation pathways, which was consistent with subsequent GO and KEGG enrichment findings. Collectively, these network analyses revealed the interaction patterns among differential proteins and provided additional support for downstream functional investigation

### 3.5 Multi-Omics Correlation Analysis Reveals Associations Between Proteomic and Metabolomic Profiles

To explore the association patterns between proteomic and metabolomic alterations, Pearson correlation analysis was performed to quantify the correlations between differential proteins and metabolites. A correlation matrix was subsequently generated and visualized as a heatmap (Fig. 8).

**Figure 8.**
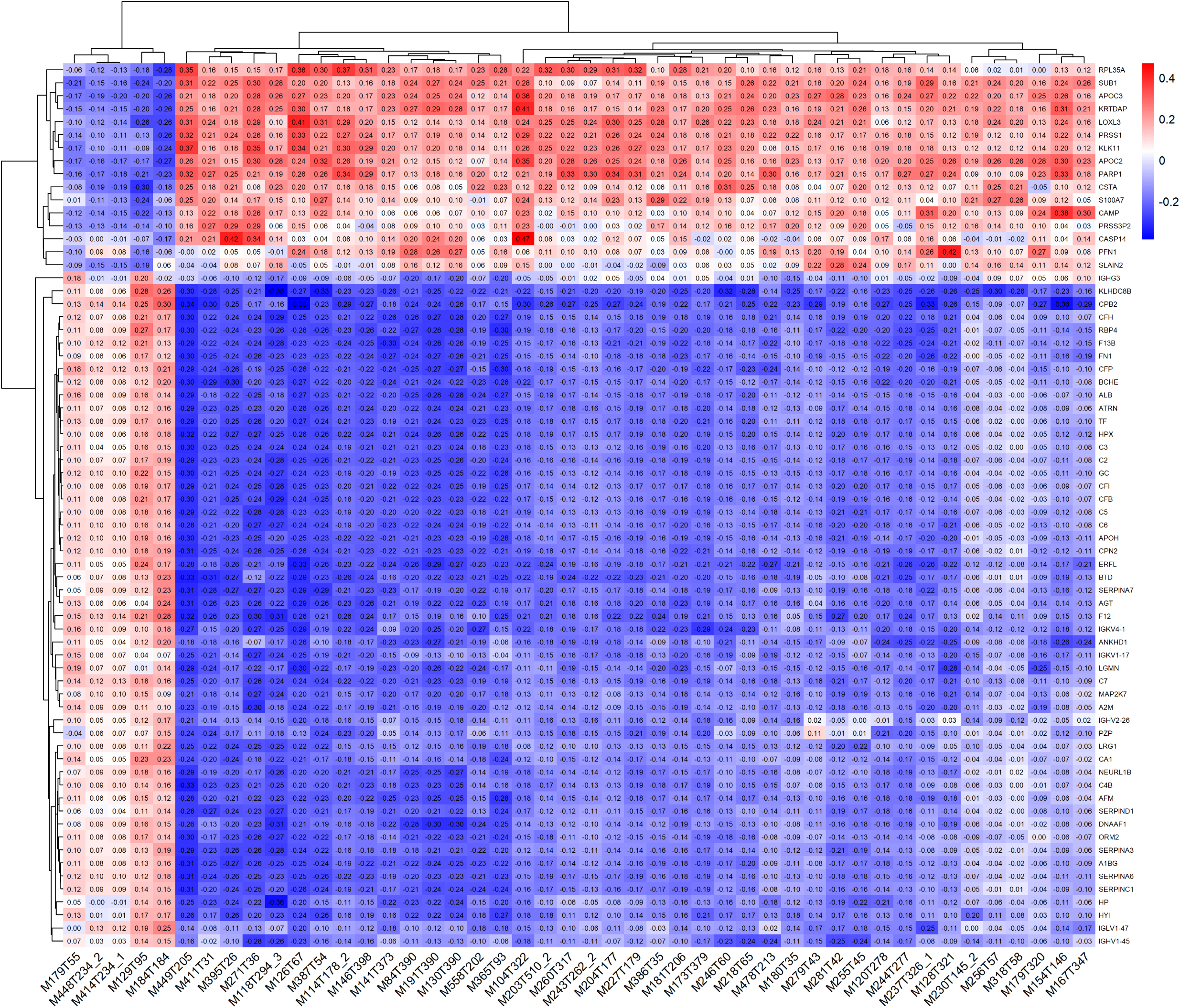
Pearson correlation heatmap illustrating the associations between proteins and metabolites. Rows correspond to proteins, while columns represent metabolite features. The heatmap color scale ranging from blue to red indicates the direction of correlations, with blue denoting negative associations and red representing positive associations. The values annotated within each cell correspond to Pearson correlation coefficients (r values).

From this heatmap, we observed a spectrum of associations between proteins and metabolites, ranging from positive to negative. From an overall trend perspective, certain proteins and multiple metabolites exhibited consistent patterns of change, suggesting they may participate in common biological processes or regulatory networks. Others, however, showed inverse relationships with certain metabolites, pointing to potentially opposing or counterbalancing roles in relevant signaling networks. Taken together, these coordinated patterns across the proteomic and metabolomic layers strengthen the case for using differential analysis and Mendelian randomization to prioritize key molecules, and for building integrated diagnostic models.

### 3.6 Functional Enrichment Analysis in Proteomics and Metabolomics

GO enrichment analysis revealed that differentially abundant proteins between benign and malignant pulmonary nodules clustered primarily in complement activation, humoral immune regulation, protein maturation, and coagulation-related biological processes (Fig. 9A, C). At the cellular component level, these proteins concentrated in blood granules, secretory granules, and endoplasmic reticulum compartments. Molecular function annotation further highlighted peptidase regulatory activity, antigen binding, and molecular carrier activity.

**Figure 9.**
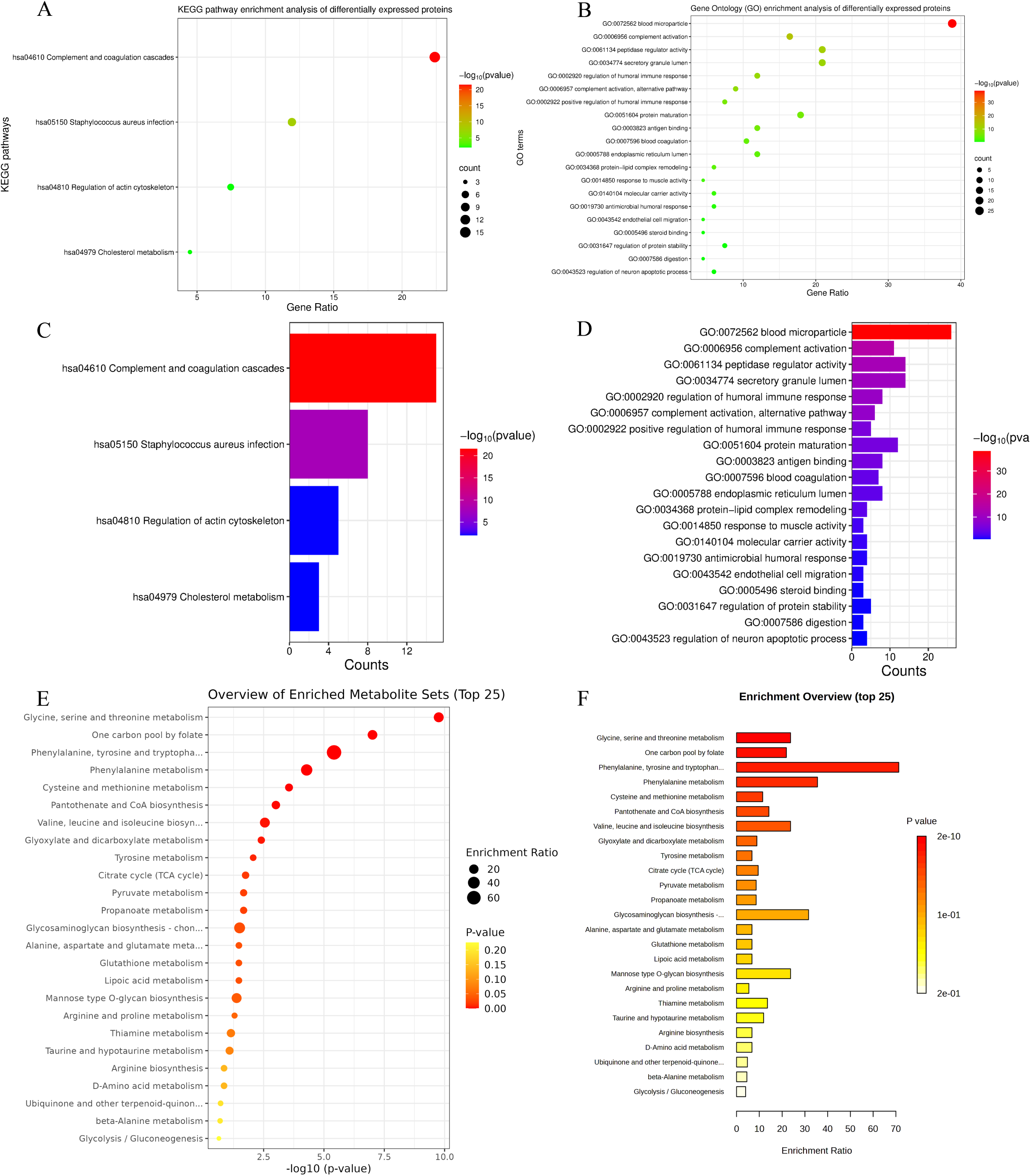
Functional enrichment profiling of differential proteins and metabolites. (A) The enriched KEGG pathways associated with differentially expressed proteins are displayed using a bubble plot.(B) GO enrichment analysis for differential proteins, covering biological process (BP), cellular component (CC), and molecular function (MF) categories, visualized by bubble plots. (C) Bar plot visualization of KEGG pathway enrichment analysis based on differentially expressed proteins. (D) GO enrichment results of differential proteins shown as bar plots. (E) Pathway enrichment analysis of differential metabolites visualized by bubble plots. (F) Bar plot presentation of pathway enrichment results for differential metabolites. For bubble plots, dot size corresponds to the number of enriched molecules, whereas color intensity reflects enrichment significance. For bar plots, bar length indicates enrichment degree, and color represents statistical significance.

KEGG pathway analysis identified the complement and coagulation cascades as the top enriched pathway among differential proteins (Fig. 9C, D). Pathways related to Staphylococcus aureus infection, actin cytoskeleton regulation, and cholesterol metabolism also emerged as significantly represented. Thus, immune dysregulation, coagulation disturbances, cytoskeletal remodeling, and lipid metabolic shifts appear to converge in pulmonary nodule progression.

For metabolomic data, differential metabolites showed enrichment mainly in amino acid-related metabolic pathways and one-carbon metabolism pathways, including glycine, serine, and threonine metabolism, folate-mediated one-carbon metabolism, phenylalanine metabolism, and cysteine and methionine metabolism. Energy-related pathways, including the tricarboxylic acid cycle and pyruvate metabolism, also exhibited potential enrichment patterns (Fig. 9E, F).

Integrated analysis of proteomic and metabolomic enrichment profiles revealed coordinated disturbances involving immune regulation, coagulation processes, and metabolic reprogramming. Proteomic alterations were mainly associated with complement and coagulation pathways, whereas metabolomic changes were characterized by abnormalities in amino acid metabolism and one-carbon metabolism. Together, these multi-omics alterations may constitute an interconnected immune–coagulation–metabolic regulatory network, contributing to tumor microenvironment remodeling and malignant transformation of pulmonary nodules.

### 3.7 Development of Machine Learning Diagnostic Models Combining Proteomics and Metabolomics

To assess the diagnostic performance of the identified biomarkers, four candidate proteins and one metabolite were fed into machine learning models. Z-score normalization was applied beforehand to minimize the influence of different measurement scales. Following random allocation, 70% of the samples were assigned to the training set, while the remaining 30% were reserved for validation. Six classification approaches, namely Random Forest, Elastic Net, Logistic Regression, Support Vector Machine (SVM), XGBoost, and Decision Tree, were then implemented for the construction of diagnostic prediction models.Performance was gauged by ROC curves and corresponding area under the curve (AUC) values, along with other classification metrics.

Across both cohorts, all six models delivered strong classification performance, with high AUC values and favorable confusion matrices (Fig. 10 and Fig. 11). The selected biomarker panel thus retained robust discriminative power regardless of algorithmic approach. Among the six, logistic regression outperformed the others (Fig. 10G), attaining an AUC of 0.995 in the validation set and 1.000 in the training set, indicating its superior capability in distinguishing benign from malignant pulmonary nodules.

**Figure 10:**
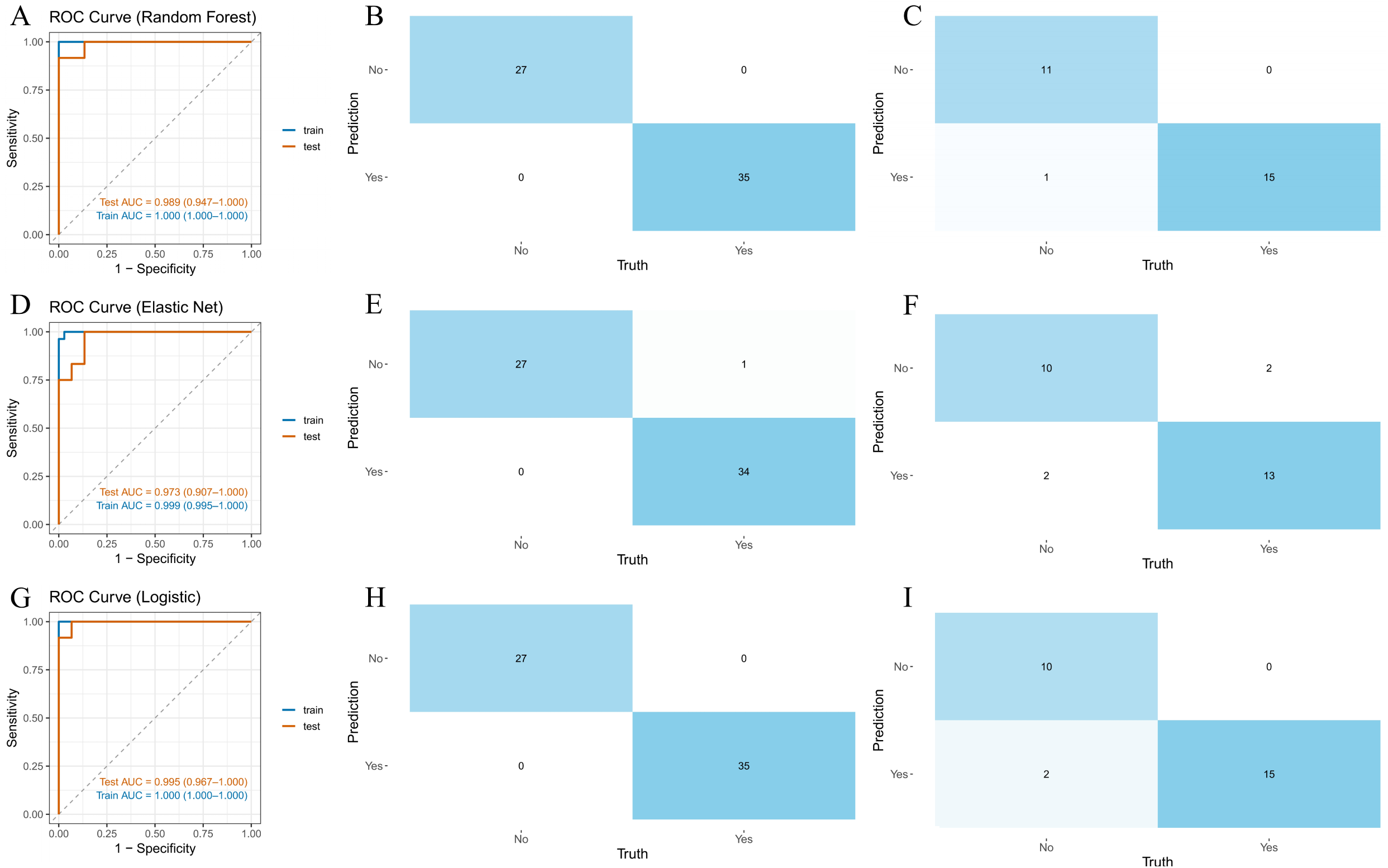
Results of the development and validation of machine learning-based diagnostic models (Random Forest, Elastic Net, Logistic Regression)

**Figure 11.**
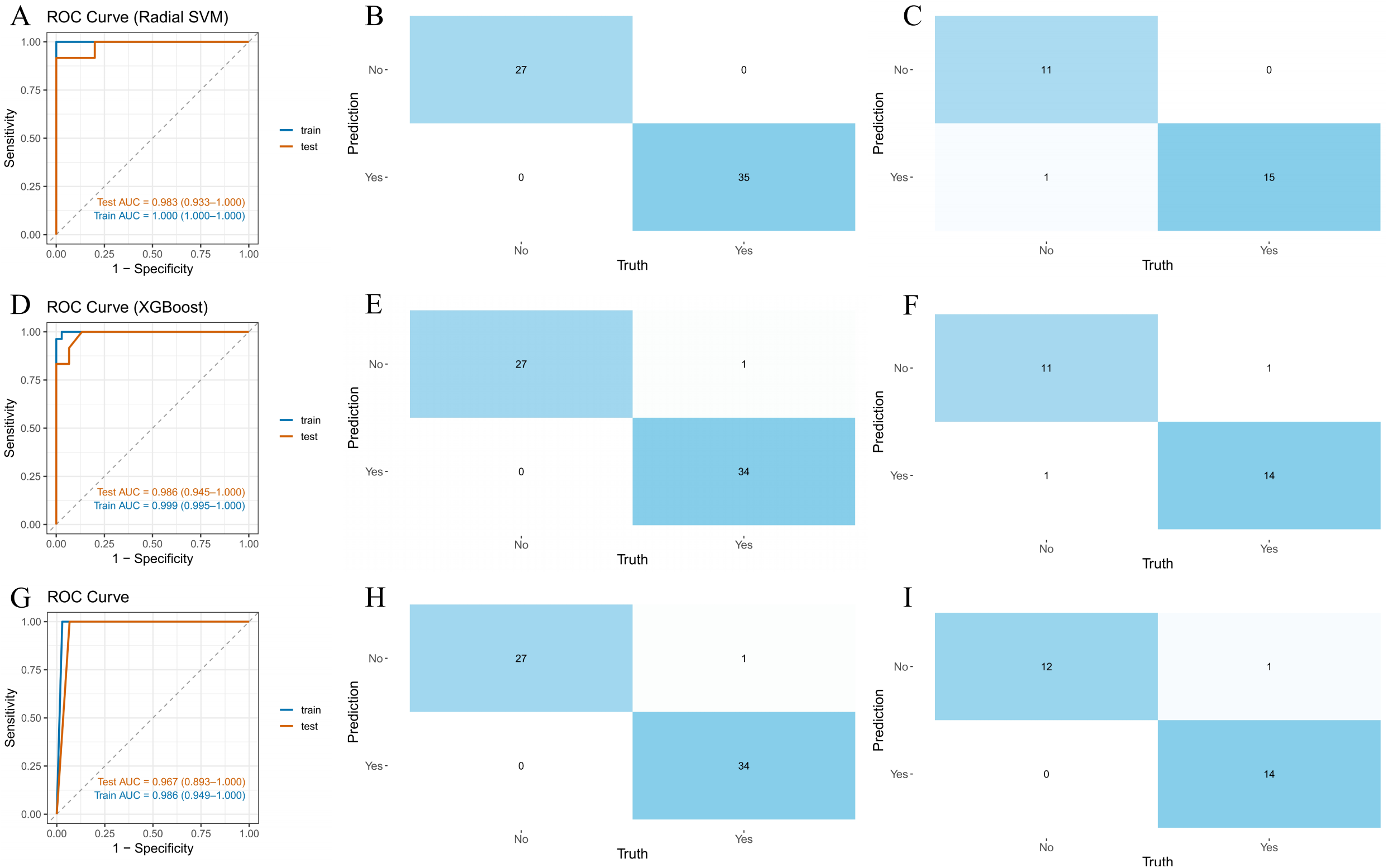
Construction and validation results of machine learning-based diagnostic models (Radial SVM, XGBoost, and Decision Tree). ROC curves for the training and validation cohorts of each model are presented in Fig. 10A, 10D, 10G and Fig. 11A, 11D, 11G. Models with higher AUC values exhibited stronger discriminative ability. The corresponding AUC values of all models are summarized in Table 2. The confusion matrices for model prediction performance in the training and validation cohorts are displayed in Fig. 10B, 10C, 10E, 10F, 10H, 10I and Fig. 11B, 11C, 11E, 11F, 11H, 11I. In each confusion matrix, the upper-left and lower-right quadrants represent correctly classified samples, whereas the upper-right and lower-left quadrants indicate misclassified samples. The detailed classification results are provided in Table 3.

**Table 2.** AUC Values of Different Machine Learning Models in the Training and Validation Sets.

| Model | Training Set AUC | Validation Set AUC |
|---|---|---|
| Random Forest | 1.000 | 0.989 |
| Elastic Net | 0.999 | 0.973 |
| Logistic Regression | 1.000 | 0.995 |
| Radial SVM | 1.000 | 0.983 |
| XGBoost | 0.999 | 0.986 |
| Decision Tree | 0.986 | 0.967 |

**Table 3:** Confusion Matrices for Various Machine Learning Models.

| Model | Dataset | TN | FP | FN | TP | Accuracy |
|---|---|---|---|---|---|---|
| Random Forest | Training set | 27 | 0 | 0 | 35 | 1.0 |
| Random Forest | Validation set | 11 | 0 | 1 | 15 | 0.963 |
| Elastic Net | Training set | 27 | 1 | 0 | 34 | 0.984 |
| Elastic Net | Validation set | 10 | 2 | 2 | 13 | 0.852 |
| Logistic Regression | Training set | 27 | 0 | 0 | 35 | 1.0 |
| Logistic Regression | Validation set | 10 | 0 | 2 | 15 | 0.926 |
| Radial SVM | Training set | 27 | 0 | 0 | 35 | 1.0 |
| Radial SVM | Validation set | 11 | 0 | 1 | 15 | 0.963 |
| XGBoost | Training set | 27 | 1 | 0 | 34 | 0.984 |
| XGBoost | Validation set | 11 | 1 | 1 | 14 | 0.926 |
| Decision Tree | Training set | 27 | 1 | 0 | 34 | 0.984 |
| Decision Tree | Validation set | 12 | 1 | 0 | 14 | 0.963 |

Note: TN, true negative (correctly classified benign pulmonary nodules); FP, false positive (benign pulmonary nodules incorrectly classified as malignant); FN, false negative (malignant pulmonary nodules incorrectly classified as benign); TP, true positive (correctly classified malignant pulmonary nodules).

### 3.8 Cross-omics localization and transcriptomic validation of CPB2

Among the four candidate proteins mentioned above, CPB2 appears in the intersection of the set of genes associated with ADMA (NG, NG-dimethyl-L-arginine) in the GeneCards database and the list of candidate differentially expressed proteins. CPB2 encodes carboxypeptidase B2 (TAFI), a key regulatory molecule linking coagulation and fibrinolysis. Its cross-omics localization suggests that it may act as a bridge molecule linking ADMA metabolic dysregulation to abnormalities in the coagulation system; therefore, it was selected as the core target for subsequent transcriptomic validation.

To comprehensively characterize the transcriptional expression pattern of CPB2, independent validation was performed using GEO transcriptomic datasets. The GSE135304 whole-blood dataset consisted of 220 benign pulmonary nodule samples and 314 malignant pulmonary nodule samples. Probe annotation was performed according to the corresponding platform information, and when multiple probes represented CPB2, the probe with the highest mean expression value was selected for subsequent analysis. The transcriptional level of CPB2 in malignant pulmonary nodules was slightly lower than that in benign pulmonary nodules (Wilcoxon rank-sum test, P = 3.29 × 10⁻³, Figure 12A). Meanwhile, its ability to discriminate between benign and malignant pulmonary nodules was relatively limited when considered individually (AUC = 0.575, 95% CI: 0.526–0.624, Figure 12B).

**Figure 12.**
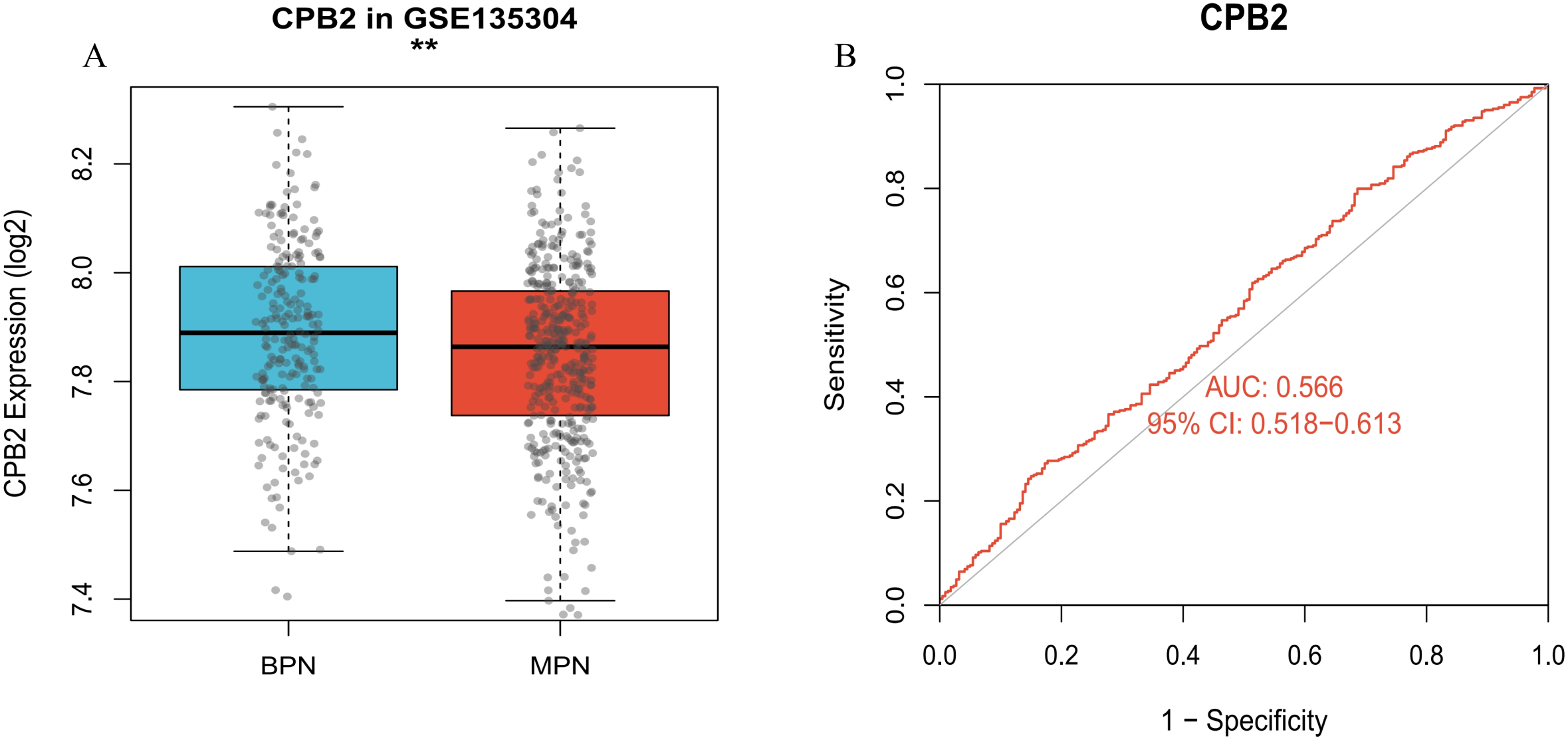
Results of external validation of GEO data; (A): Box plot of CPB2 expression levels based on GSE135304 data; (B): ROC curve based on GSE135304 data.

This dataset revealed a distinct expression pattern of CPB2 in whole-blood samples,This finding was contrary to the trend observed in the plasma proteomic study, suggesting that differences between transcriptional and protein-level expression may reflect the influence of multiple regulatory factors.

### 3.9 Analysis of CPB2-Associated Immune Cell Infiltration

To profile the tumor immune microenvironment, CIBERSORT analysis was performed to quantify the relative infiltration levels of 22 immune cell types across lung cancer samples.Fractions were normalized such that the total immune cell proportion summed to 1 per sample. Stacked bar plots revealed diverse immune cell compositions across individual samples, reflecting substantial heterogeneity within the tumor immune microenvironment (Fig. 13A).

**Figure 13.**
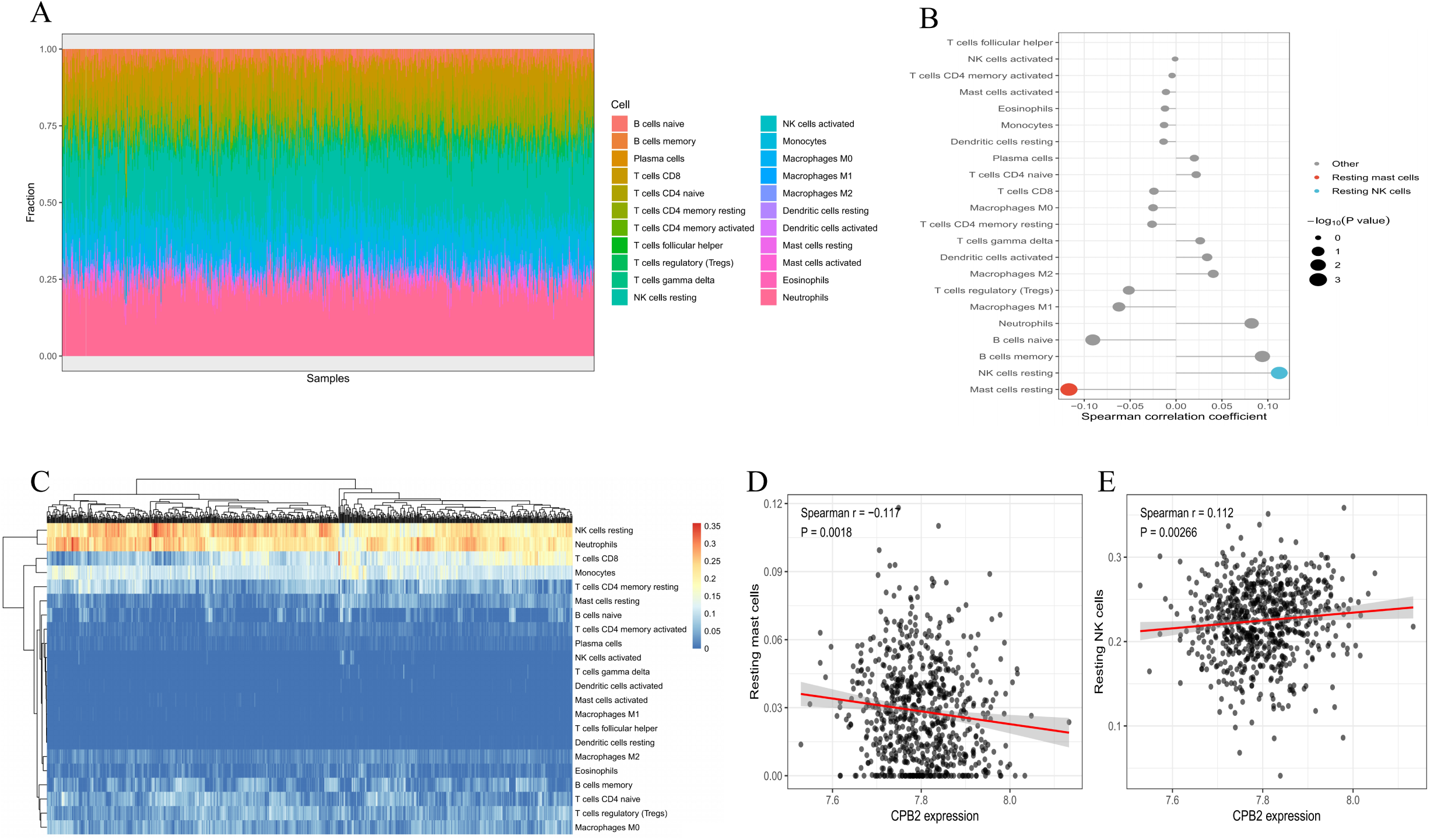
Immune infiltration analysis based on CIBERSORT. (A) Stacked bar plot depicting the relative proportions of 22 immune cell populations across samples.(B) Association of CPB2 expression with the infiltration levels of 22 immune cell populations.(C) Heatmap displaying the infiltration profiles of 22 immune cell populations. (D) Correlation analysis between CPB2 expression and resting mast cell infiltration. (E) Correlation analysis between CPB2 expression and resting NK cell infiltration.

Spearman correlation analysis was performed to assess the associations between CPB2 expression and the relative infiltration levels of 22 immune cell subsets, with the correlation patterns visualized using a lollipop plot. (Fig. 13B). CPB2 expression correlated significantly with several immune populations. Resting mast cells correlated negatively with CPB2 levels, whereas resting natural killer (NK) cells correlated positively (P < 0.05).

Infiltration profiles across all 22 immune cell types were further examined by heatmap (Fig. 13C). Considerable variation in immune cell composition emerged among lung cancer samples, underscoring the heterogeneity of the tumor immune microenvironment. Resting NK cells and neutrophils reached relatively higher infiltration levels in specific samples, pointing to inter-individual differences in immune landscape and warranting closer exploration of CPB2’s role in immune modulation.

Scatter plots confirmed the relationships between CPB2 expression and the two key immune subsets. CPB2 levels correlated negatively with resting mast cell infiltration (Spearman’s r = −0.117, P = 0.0018; Fig. 13D) and positively with resting NK cell infiltration (Spearman’s r = 0.112, P = 0.00266; Fig. 13E). Together, these data link CPB2 expression to distinct immune infiltration patterns—specifically involving resting mast cells and resting NK cells, offering further evidence for the involvement of CPB2 in tumor immune microenvironment regulation.

Additionally, immune infiltration patterns were compared between samples with high and low CPB2 expression to identify potential differences in immune cell composition. Differences in the infiltration abundance of individual immune cell populations between the two groups were assessed using the Wilcoxon rank-sum test.Because follicular helper T cells showed no detectable infiltration in any sample (0%), this cell population was excluded from further analysis. Comparative results for the remaining 21 immune cell populations are provided in the Supplementary Materials Fig. S2.

## Discussion

Accurate classification of pulmonary nodules remains a major challenge in clinical practice. Although low-dose computed tomography (LDCT) has become the primary approach for pulmonary nodule detection, its limited specificity often results in false-positive findings and difficulties in accurately distinguishing malignant lesions from benign nodules ^[19]^. Therefore, complementary molecular approaches are needed to improve the accuracy of pulmonary nodule assessment. In contrast to single-biomarker strategies, this study integrated plasma proteomic and metabolomic profiles with machine learning approaches to establish a multi-marker diagnostic model. Our results identified ADMA, CPB2, KLK11, SERPIND1, and BTD as candidate biomarkers with potential value for differentiating benign and malignant pulmonary nodules.

Metabolomics has become an important approach for exploring disease-related metabolic alterations and identifying potential biomarkers with clinical application value ^[20]^. Previous studies have reported that several plasma metabolites, including β-hydroxybutyric acid, citrulline, carnitines (carnitine and acetyl-carnitine), succinic acid, citric acid, tryptophan, lysoPCs (lysoPC a C18:2, lysoPC a C18:0, and lysoPC a C16:0), and PC ae C40:6, are altered in patients with lung cancer ^[21][22][23]^. In the present study, metabolomic analysis identified 46 differential metabolites between benign and malignant pulmonary nodules, providing candidate metabolic features for disease discrimination.

Considering that metabolites often exert biological effects through interactions with proteins, potential targets of ADMA were explored using the SwissTargetPrediction database. Among the predicted targets, CPB2 was identified, suggesting a possible association between ADMA-related metabolic changes and CPB2-mediated biological processes, which may provide a basis for further investigation of the underlying mechanisms.

Proteomics provides an important tool for studying the onset and progression of lung cancer, molecular subtyping, and biomarker screening, demonstrating promising prospects for clinical translation. Previous studies have identified 647 proteins in the serum of NSCLC patients, 101 of which were significantly associated with NSCLC. Furthermore, the high expression of A1BG and LRG1 in both blood and tumor tissues was validated, suggesting that the peripheral blood proteome can reflect molecular abnormalities in tumor tissues^[24]^. This study utilized proteomics to screen for 68 differentially expressed proteins, providing potential biomarkers for the diagnosis of benign and malignant lung nodules. Building on this, to further evaluate the biological relevance of the differentially expressed proteins from a disease-association perspective, this study performed an intersection analysis between lung nodule-associated genes in the GeneCards database and all differentially expressed proteins (68 in total), finding that both CPB2 were present in the intersection. Among these, CPB2 was supported by both Mendelian randomization causal evidence and disease-association analysis and can be further explored as a key candidate molecule for subsequent mechanistic discussions.

Metabolomics or proteomics alone may not provide conclusive evidence for distinguishing between benign and malignant pulmonary nodules; therefore, we adopted a combined multi-omics and Mendelian randomization approach to screen for biomarkers.

Mendelian randomization (MR) is a genetic epidemiological approach that uses inherited genetic variants as instrumental variables to investigate whether observed associations between biological exposures and disease outcomes may reflect causal effects. By leveraging genetic information, MR analysis can partially limit the impact of conventional confounding factors and reverse causation. In this study, the combination of metabolomic profiling, proteomic analysis, and MR approaches facilitated the identification of molecular candidates showing both differential expression patterns and genetically supported associations with pulmonary nodule malignancy. Because suitable GWAS datasets specifically distinguishing benign from malignant pulmonary nodules are currently limited, we used available GWAS data comparing patients with lung cancer and healthy controls for the Mendelian randomization analysis. Although this approach does not directly address the transformation from benign to malignant pulmonary nodules, it provides complementary evidence regarding the potential causal relevance of the identified metabolites to lung cancer. Future studies incorporating GWAS datasets specifically designed for benign and malignant pulmonary nodules are warranted to further validate these findings.

Using this integrated strategy, ADMA and four plasma proteins, including CPB2, KLK11, SERPIND1, and BTD, were prioritized as potential biomarkers supported by both molecular evidence and causal inference.

Machine learning approaches have been increasingly applied in disease diagnosis and biomarker discovery due to their ability to integrate complex biological features and establish predictive models ^[25]^. In this study, machine learning models were further applied to evaluate the diagnostic value of the identified biomarkers. The model incorporating ADMA and the four candidate proteins showed favorable performance in distinguishing benign and malignant pulmonary nodules, suggesting that integrating biomarkers supported by genetic evidence may improve the reliability and biological interpretability of diagnostic models. Furthermore, MR-based feature selection reduced the number of candidate variables and may help decrease the risk of overfitting during model construction. Combined with cross-validation and validation procedures, this strategy provides a more robust framework for developing biomarker-based diagnostic models.

The markers identified in this study—CPB2, SERPIND1, KLK11, BTD, and ADMA—collectively point to three core processes in the onset and progression of lung cancer: coagulation-fibrinolysis imbalance, protease-mediated invasion and microenvironment remodeling, and abnormalities in metabolic and nitric oxide (NO) pathways. Among these, CPB2 (TAFI) serves as a key bridge molecule linking coagulation and fibrinolysis; it can be activated by thrombin, thrombomodulin, or fibrinolysin, and inhibits fibrinolysis by cleaving lysine residues at the C-terminal end of fibrin; In NSCLC, TAFI activity and F1+2 and TFPI levels are elevated,suggesting that lung cancer is associated with a marked hypercoagulable and antifibrinolytic state, which facilitates tumor cell adhesion, intravascular survival, and distant metastasis.

SERPIND1 encodes heparin cofactor II (HCII), a serine protease inhibitor involved in the regulation of thrombin activity under heparin- or dermatan sulfate-dependent conditions. Beyond its role in coagulation control, HCII has also been implicated in inflammatory responses and cancer-associated biological processes. Previous evidence in non-small cell lung cancer suggests that elevated HCII levels are correlated with increased recurrence risk and poorer overall survival outcomes. Mechanistically, HCII has been reported to facilitate tumor cell motility and invasion by affecting filopodia formation through the PI3K-Rac1-Cdc42 signaling pathway ^[26]^. Furthermore, suppression of SERPIND1 expression reduces lung cancer cell proliferation and migration, indicating that SERPIND1 may contribute to malignant progression through extracellular matrix remodeling and modulation of the tumor immune microenvironment.

These findings provide a possible biological explanation for the elevated SERPIND1 levels observed in malignant pulmonary nodules in our study. The increased expression of SERPIND1 may reflect alterations in coagulation-related pathways and extracellular matrix remodeling during tumor development, suggesting that SERPIND1 could participate in biological processes associated with pulmonary nodule malignancy.

Recent reviews have clearly indicated that KLK5, KLK6, KLK8, KLK11, and KLK14 are among the major regulated proteases involved in disease progression in lung cancer ^[27]^.This study found that KLK11 expression levels were significantly lower in malignant lung nodules than in benign nodules. Although this finding may initially appear inconsistent with previous reports of high KLK11 expression in lung cancer, the apparent discrepancy is largely attributable to differences in the comparison groups. Rather than contradicting previous findings, our results support the proposed tumor-suppressive role of KLK11 in lung cancer ^[28]^.

Previous studies have primarily used normal lung tissue as the control, in which the observed upregulation of KLK11 may reflect an early compensatory antitumor response. In contrast, the present study used benign pulmonary nodules as the comparison group, where active inflammation and tissue repair may themselves induce substantial KLK11 expression.Against this backdrop, the relative downregulation of KLK11 in malignant nodules due to epigenetic silencing serves precisely as a key marker of the loss of tumor-suppressing constraints and the onset of malignant transformation [29]. This explanation is fully consistent with KLK11’s function in inhibiting the TGF-β/AKT pathway, suggesting that detecting relative KLK11 deficiency—rather than merely high expression—has greater clinical value for distinguishing malignant nodules.

BTD encodes biotinidase, which is responsible for recycling protein-bound biotin. Together with SMVT-mediated biotin uptake and HLCS-mediated protein biotinylation, these processes maintain cellular biotin homeostasis.Biotin is also an essential cofactor for various biotin-dependent carboxylases and is involved in key metabolic processes such as fatty acid synthesis, gluconeogenesis, and amino acid metabolism; therefore, BTD is more likely to participate in the biological processes of lung cancer through fatty acid synthesis, energy metabolism, and growth signaling reprogramming ^[30]^. Existing studies have detected biotinidase(BTD) in the serum glycoproteinome of lung cancer, suggesting that it may reflect tumor-associated metabolic remodeling and is particularly suitable as a metabolic readout molecule in liquid biopsy^[31]^.

ADMA is an endogenous NO synthase inhibitor that is elevated in the plasma of lung cancer patients ^[32][33]^; Elevated ADMA levels can inhibit NO production, leading to vascular dysfunction, enhanced inflammatory responses, and pulmonary tissue remodeling. Additionally, the ADMA/DDAH2 axis is associated with the invasiveness and angiogenesis of lung adenocarcinoma, suggesting that the L-arginine/ADMA/NO pathway may be a key mechanism influencing lung cancer progression ^[34][35]^. Taken together, these five molecules collectively reveal the systemic pathological basis of lung cancer from multiple levels—including hypercoagulability and antifibrinolysis, protease/ECM remodeling, IGF signaling, biotin metabolism, and NO biology—and provide a mechanistic basis for constructing a combined biomarker model.

Overall, this study integrated plasma metabolomic and proteomic profiles with Mendelian randomization analysis to identify one metabolite (ADMA) and four candidate proteins (CPB2, KLK11, SERPIND1, and BTD) with potential value for distinguishing benign and malignant pulmonary nodules. GO/KEGG enrichment analysis, PPI network analysis, and Pearson correlation analysis indicated that these candidate biomarkers were mainly associated with biological processes related to complement and coagulation cascades, as well as amino acid metabolism. The correlation patterns between proteomic and metabolomic alterations provided additional functional evidence supporting the selection of candidate biomarkers.

Beyond individual biomarker identification, the selected molecular features were further evaluated through machine learning modeling. The resulting classification models showed the potential of integrating protein and metabolite information to improve the discrimination of benign and malignant pulmonary nodules. Subsequent cross-omics analysis incorporating differentially expressed proteins and GeneCards annotations prioritized CPB2 as a candidate molecule, which was further examined in an independent GEO cohort. Interestingly, CPB2 transcript levels were reduced in the whole-blood dataset, in contrast to the increased CPB2 protein levels observed in our plasma proteomic analysis. This discrepancy may reflect differences in biological compartments and molecular levels, as CPB2 is expressed not only in the liver but also in megakaryocytic and monocytic cells, and its transcript abundance may vary with cellular state ^[36]^. Therefore, changes in whole-blood CPB2 transcription may not directly reflect circulating CPB2 protein abundance, and the discordant findings warrant further validation using matched blood samples at both the transcript and protein levels.

Moreover, immune infiltration analysis indicated that CPB2 expression was correlated with alterations in specific immune cell populations, suggesting a possible relationship between CPB2 and the tumor immune microenvironment. These findings provide additional evidence for investigating the biological role of CPB2 during pulmonary nodule malignant transformation.

Despite the identification of candidate biomarkers and the development of a predictive model for pulmonary nodule classification, several limitations should be acknowledged. The current study was based on a relatively limited sample size from a single center, which may affect the reproducibility and broader applicability of the findings. In addition, the performance of the proposed model requires confirmation in independent external cohorts with larger and more diverse populations before clinical translation. Furthermore, although multi-omics analyses provided biological insights into the candidate molecules, experimental validation of their underlying mechanisms was not performed. Future studies incorporating functional experiments and translational approaches are warranted to further elucidate the roles of these biomarkers and enhance the biological interpretability of the model.

## Author contributions

Wenzhuo Mu, Jiahao Zhang, and Xiangyun Li contributed to the study design, data processing, result visualization, and drafting of the initial manuscript. Xiaohong Bao contributed to the acquisition of clinical data. Jing Zhou, Hao Fan, and Qi Chen contributed to experimental data organization and partial data analysis. Baofu Chen, Lei Zhang, and Ji-Cheng Li contributed to sample processing and research implementation. Lei Zhang and Ji-Cheng Li were responsible for the study conceptualization, project supervision, research management, funding acquisition. All authors participated in manuscript revision and approved the final version of the manuscript.

## Acknowledgements

We gratefully acknowledge all patients with benign pulmonary nodules and those with malignant pulmonary nodules who participated in this study.We thank all the participants.We gratefully acknowledge the support of School of Basic Medical Sciences, Henan University.

## Funding

This work was supported by the Henan Provincial Natural Science Foundation (No.262300421552), the Key R&D and Promotion Projects in Henan Province (Nos. 262102310430, 262102310397) and National Innovation and Entrepreneurship

Training Program for College students (No.202610475155).

## Ethics approval and consent to participate

All clinical samples used in this study were obtained from patients after informed consent was obtained. The study protocol was reviewed and approved by the Ethics Committee of Ethics Committee of Taizhou Hospital(Taizhou University Hospital)(Approval No. 2023-009-01).

## Data availability

All data supporting the findings of this study are available within the article and its Supplementary Information files. The datasets supporting the results presented in this study are available from the Gene Expression Omnibus (GEO) database under the accession number GSE135304 (https://www.ncbi.nlm.nih.gov/geo/query/acc.cgi?acc=GSE135304). Information related to GeneCards was obtained from the GeneCards database (https://www.genecards.org/card/CPB2?search=CPB2). Supplementary Figures and Tables are provided with this submission, including Figure S1: Mendelian randomization analysis of proteomic biomarkers; and Table S2: Comparison of 21 immune cell populations.

