## Supplementary Materials for "Multi-omics integration identifies a plasma biomarker panel for distinguishing benign and malignant pulmonary nodules with machine learning model development"

**Supplementary Figure S1. Mendelian randomization analysis and sensitivity analyses of the four candidate proteins**
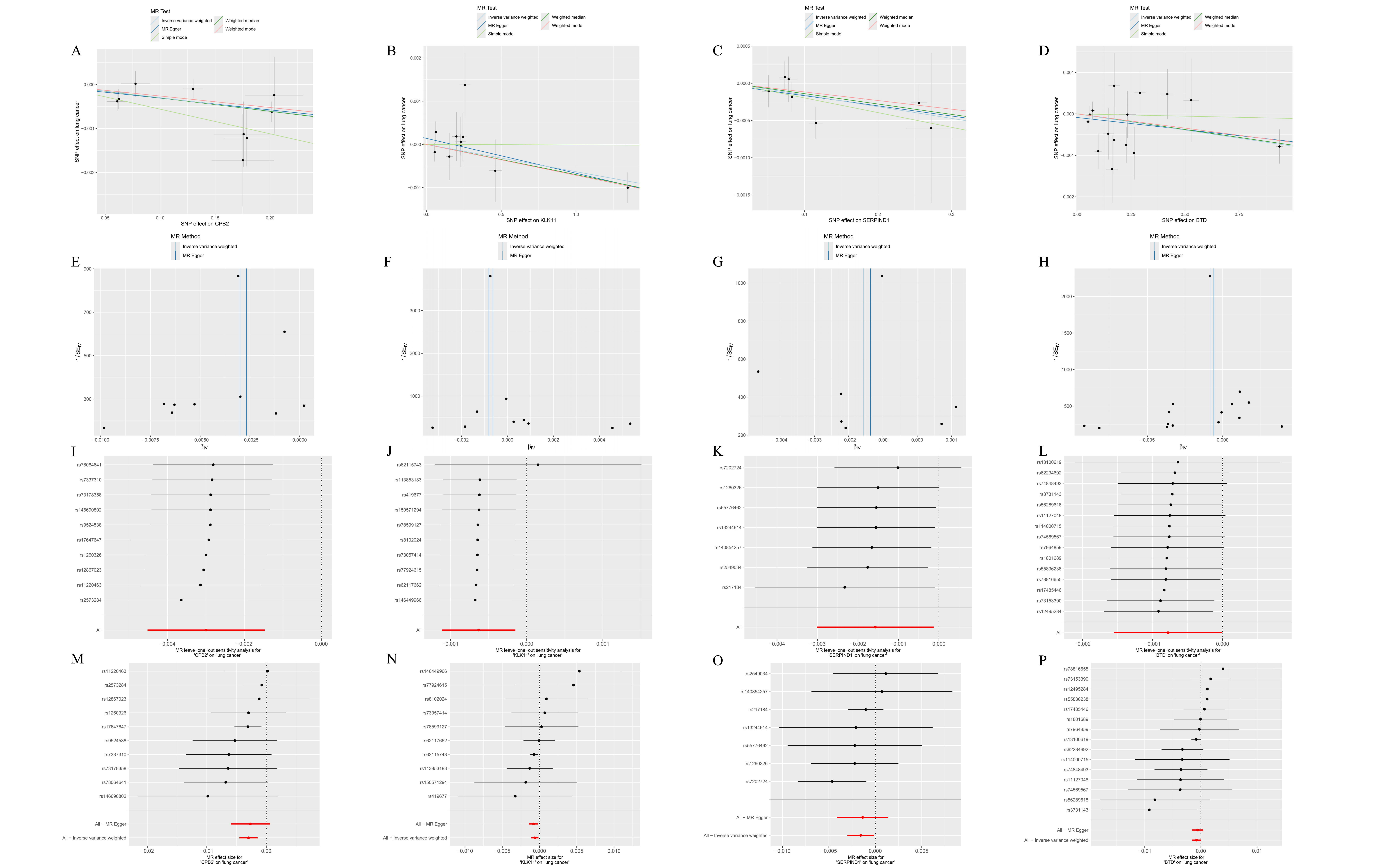

(A–D) Scatter plots of CPB2, KLK11, SERPIND1, and BTD; (E–H) Funnel plots of CPB2, KLK11, SERPIND1, and BTD; (I–L) Leave-one-out sensitivity analysis plots of CPB2, KLK11, SERPIND1, and BTD; (M–P) Forest plots for CPB2, KLK11, SERPIND1, and BTD.

**Supplementary Figure S2. Comparison of immune cell infiltration between the high- and low-CPB2-expression groups.**

Immune cell infiltration proportions were estimated using the CIBERSORT algorithm. Samples were stratified into high- and low-CPB2-expression groups according to the median CPB2 expression level, and differences in the estimated abundance of individual immune cell populations were assessed using the Wilcoxon rank-sum test. T follicular helper cells were excluded because their estimated infiltration proportion was zero across all samples. (A–U) Boxplots showing the infiltration levels of the 21 immune cell populations included in the analysis.

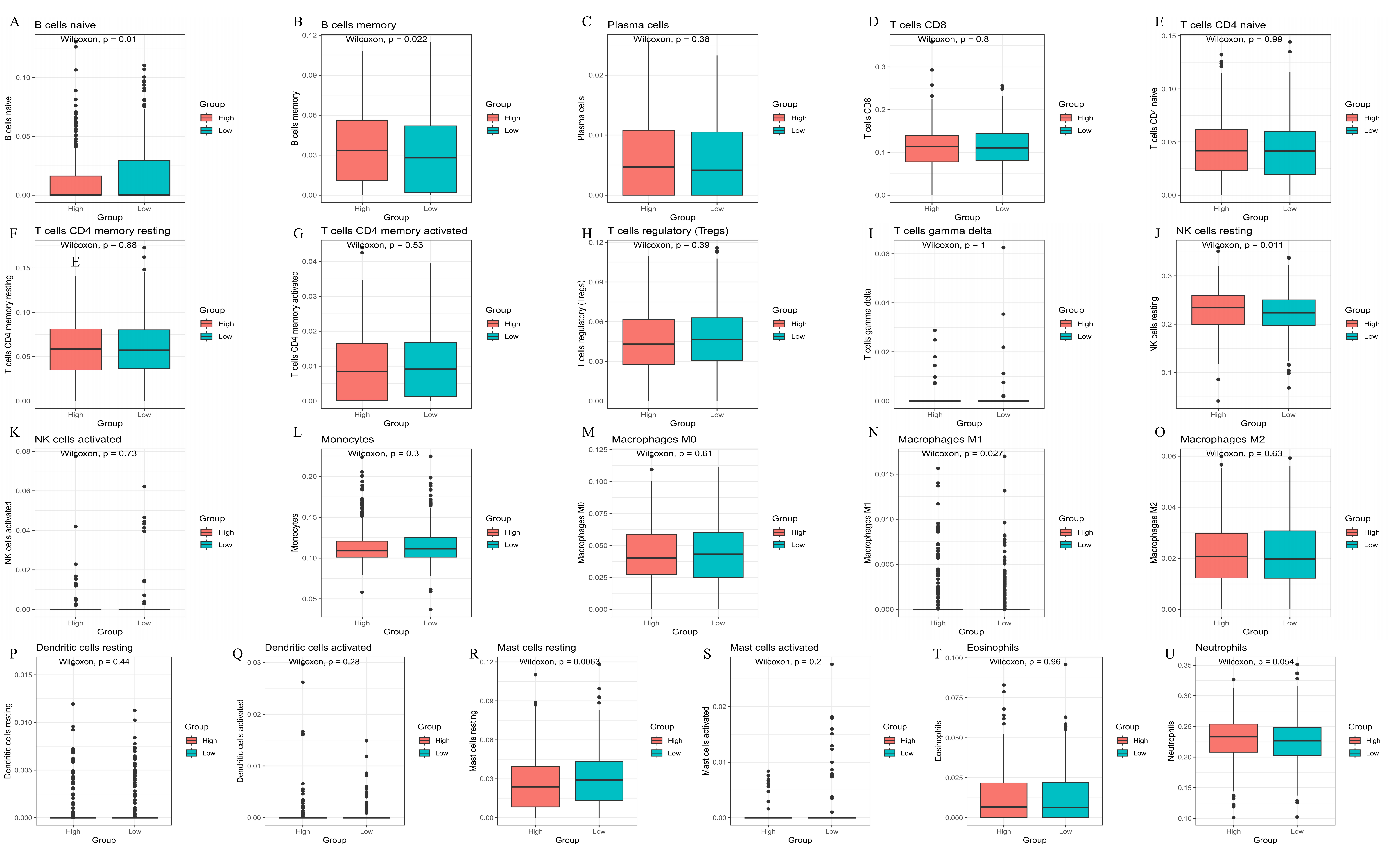

(A–U) Boxplots showing the infiltration levels of the 21 immune cell populations assessed using the Wilcoxon rank-sum test.

**Supplementary Table S1. Differentially expressed metabolites identified between benign and malignant pulmonary nodules.**

Fold change (FC) represents the relative abundance ratio between malignant pulmonary nodules (MPN) and benign pulmonary nodules (BPN). Metabolites with FC > 1 were classified as upregulated, whereas those with FC < 1 were classified as downregulated. VIP indicates the variable importance in projection score.

| Metabolite | Fold change (FC) | P value | VIP | Regulation |
| --- | --- | --- | --- | --- |
| D-gluconate | 1.450 | 0.001715267 | 3.986 | Up |
| Glycochenodeoxycholate | 1.750 | 0.043490286 | 3.744 | Up |
| Theophylline | 10.402 | 0.039920191 | 1.566 | Up |
| 3,5,9-trioxa-4-phosphatetracosan-1-aminium,7-(acetyloxy)-24-carboxy-4-hydroxy-n,n,n-trimethyl-, inner salt, 4-oxide, (r)- | 1.167 | 0.01220879 | 7.053 | Up |
| Glycodeoxycholic acid | 1.784 | 0.03514147 | 1.603 | Up |
| (4e,8e)-10-(4-hydroxy-6-methoxy-7-methyl-3-oxo-1h-2-benzofuran-5-yl)-4,8-dimethyldeca-4,8-dienoic acid | 0.623 | 0.009539528 | 1.906 | Down |
| 1-oleoyl-sn-glycero-3-phosphoethanolamine | 0.701 | 0.020612437 | 1.155 | Down |
| 1-stearoyl-2-hydroxy-sn-glycero-3-phosphocholine | 0.751 | 0.040732581 | 1.611 | Down |
| 16-hydroxyhexadecanoic acid | 0.800 | 0.023197142 | 1.040 | Down |
| 17,20-dimethylprostaglandin f1.alpha. | 0.796 | 0.043980079 | 1.897 | Down |
| 4-(2-hydroxyethyl)piperazine-1-ethanesulfonic acid | 0.891 | 0.007521118 | 12.949 | Down |
| 4-nitrocatechol | 0.828 | 0.00183361 | 3.818 | Down |
| 4-pregnen-17.alpha.,20.beta.-diol-3-one-20-sulfate | 0.776 | 0.011236649 | 2.819 | Down |
| 5.alpha.-androstan-3.alpha.,17.beta.-diol-o-3-.beta.-glucuronic acid | 0.469 | 0.001938281 | 4.237 | Down |
| Alpha-d-glucose | 0.837 | 0.041676507 | 1.733 | Down |
| Cis,cis-muconic acid | 0.971 | 0.028724537 | 6.733 | Down |
| Glufosinate | 0.758 | 0.029599008 | 1.922 | Down |
| Hydroxyphenyllactic acid | 0.780 | 0.023659233 | 1.335 | Down |
| Indolelactic acid | 0.646 | 0.016713083 | 3.042 | Down |
| L-pyroglutamic acid | 0.869 | 0.021276057 | 4.560 | Down |
| Linoleic acid | 0.809 | 0.022976153 | 11.446 | Down |
| O-phosphotyrosine | 0.685 | 0.027628755 | 1.175 | Down |
| Oleic acid | 0.801 | 0.025572579 | 13.161 | Down |
| Palmitic acid | 0.904 | 0.026020317 | 6.195 | Down |
| Pregnenolone sulfate | 0.694 | 0.037568684 | 4.684 | Down |
| Pseudouridine | 0.795 | 0.030434772 | 1.398 | Down |
| Urapidil | 0.680 | 0.036522574 | 1.103 | Down |
| Uric acid | 0.867 | 0.021731846 | 2.110 | Down |
| 1-Aminocyclopropanecarboxylic acid | 0.946 | 0.04000453 | 1.230 | Down |
| 2-amino-1-phenylethanol | 0.905 | 0.04911991 | 4.204 | Down |
| 2,4,6-tri-tert-butylaniline | 0.798 | 0.01315811 | 2.504 | Down |
| 4-nitroquinoline-1-oxide | 0.943 | 0.02161492 | 1.507 | Down |
| 5-aminolevulinic acid | 0.807 | 0.01084122 | 36.201 | Down |
| Acetylcholine | 0.840 | 0.0220806 | 5.239 | Down |
| Betaine | 0.910 | 0.01584534 | 6.388 | Down |
| Creatinine | 0.745 | 0.03196093 | 7.978 | Down |
| D-glutamine | 0.942 | 0.03389843 | 1.800 | Down |
| Lauryldimethylamine oxide | 0.835 | 0.0426528 | 1.895 | Down |
| Levetiracetam | 0.562 | 0.00273471 | 1.585 | Down |
| N-acetyl-.beta.-d-mannosamine | 0.787 | 0.01097448 | 1.300 | Down |
| N-methyl-l-alanine | 0.765 | 0.00829427 | 1.332 | Down |
| Ng,ng-dimethyl-l-arginine | 0.882 | 0.03296386 | 4.709 | Down |
| P-toluenesulfonic acid | 0.750 | 0.03066679 | 1.546 | Down |
| Palmitamide | 0.734 | 0.01746147 | 1.520 | Down |
| Phytosphingosine | 0.700 | 0.03784369 | 5.576 | Down |
| Prolintane | 0.870 | 0.02659577 | 2.547 | Down |

**Supplementary Table S2. Differentially expressed proteins identified between benign and malignant pulmonary nodules.**

Positive log2FC values indicate upregulated proteins, whereas negative log2FC values indicate downregulated proteins. Fold change (FC) was calculated as 2^log2FC.

| Gene symbol | log2FC | Fold change (FC) | P value | Regulation |
| --- | --- | --- | --- | --- |
| ERFL | 1.887 | 3.698 | 6.51019E-11 | Up |
| MAP2K7 | 1.677 | 3.198 | 1.32577E-07 | Up |
| CFH | 1.502 | 2.833 | 3.91393E-11 | Up |
| ATRN | 1.479 | 2.788 | 3.01356E-08 | Up |
| CFI | 1.477 | 2.784 | 4.88776E-09 | Up |
| CFB | 1.469 | 2.767 | 4.96599E-08 | Up |
| AFM | 1.456 | 2.743 | 6.47228E-08 | Up |
| C7 | 1.421 | 2.677 | 8.16055E-10 | Up |
| IGLV1-47 | 1.406 | 2.650 | 0.002304871 | Up |
| HP | 1.369 | 2.582 | 1.00247E-06 | Up |
| SERPINA6 | 1.366 | 2.577 | 2.41281E-07 | Up |
| RBP4 | 1.353 | 2.555 | 1.00829E-10 | Up |
| C2 | 1.319 | 2.496 | 8.88833E-09 | Up |
| APOH | 1.307 | 2.474 | 1.89897E-10 | Up |
| CFP | 1.290 | 2.445 | 7.11646E-11 | Up |
| KLHDC8B | 1.263 | 2.401 | 4.08614E-08 | Up |
| TF | 1.245 | 2.371 | 9.37956E-08 | Up |
| NEURL1B | 1.239 | 2.361 | 1.83147E-08 | Up |
| GC | 1.236 | 2.356 | 3.42168E-08 | Up |
| F13B | 1.236 | 2.355 | 5.63112E-11 | Up |
| C5 | 1.210 | 2.314 | 1.77264E-09 | Up |
| C3 | 1.206 | 2.308 | 4.85118E-08 | Up |
| A2M | 1.206 | 2.307 | 3.23587E-07 | Up |
| C6 | 1.187 | 2.276 | 1.06951E-08 | Up |
| CPN2 | 1.179 | 2.264 | 6.05586E-09 | Up |
| LRG1 | 1.165 | 2.242 | 3.52642E-06 | Up |
| F12 | 1.158 | 2.231 | 1.0702E-11 | Up |
| SERPINC1 | 1.151 | 2.220 | 1.91502E-06 | Up |
| ALB | 1.150 | 2.219 | 2.11225E-07 | Up |
| IGHV2-26 | 1.149 | 2.217 | 1.49615E-05 | Up |
| CA1 | 1.135 | 2.196 | 1.14495E-05 | Up |
| IGHV1-45 | 1.129 | 2.187 | 0.00017761 | Up |
| HPX | 1.128 | 2.186 | 1.65946E-08 | Up |
| A1BG | 1.114 | 2.164 | 8.8246E-07 | Up |
| IGKV1-17 | 1.111 | 2.161 | 2.71435E-07 | Up |
| SERPIND1 | 1.110 | 2.158 | 7.57322E-08 | Up |
| BCHE | 1.105 | 2.151 | 7.96723E-09 | Up |
| IGKV4-1 | 1.102 | 2.146 | 5.21769E-09 | Up |
| IGHG3 | 1.094 | 2.134 | 3.40187E-07 | Up |
| SERPINA3 | 1.089 | 2.127 | 5.99948E-07 | Up |
| DNAAF1 | 1.082 | 2.117 | 5.23995E-07 | Up |
| SERPINA7 | 1.081 | 2.116 | 1.36493E-07 | Up |
| ORM2 | 1.078 | 2.111 | 9.46352E-07 | Up |
| PZP | 1.062 | 2.088 | 0.001113046 | Up |
| FN1 | 1.053 | 2.075 | 7.54198E-10 | Up |
| BTD | 1.047 | 2.066 | 6.01804E-08 | Up |
| LGMN | 1.047 | 2.066 | 0.001869307 | Up |
| C4B | 1.044 | 2.062 | 4.32927E-08 | Up |
| CPB2 | 1.037 | 2.052 | 1.28059E-25 | Up |
| HYI | 1.035 | 2.049 | 5.82075E-05 | Up |
| AGT | 1.010 | 2.015 | 1.11647E-07 | Up |
| ANKHD1 | 1.003 | 2.005 | 8.5761E-10 | Up |
| RPL35A | -1.002 | 0.499 | 3.27135E-11 | Down |
| CASP14 | -1.073 | 0.475 | 0.011434378 | Down |
| CAMP | -1.091 | 0.470 | 7.54521E-14 | Down |
| PFN1 | -1.098 | 0.467 | 0.034532222 | Down |
| PRSS3P2 | -1.103 | 0.466 | 1.6738E-08 | Down |
| CSTA | -1.165 | 0.446 | 3.78521E-10 | Down |
| PRSS1 | -1.200 | 0.435 | 7.2772E-22 | Down |
| KLK11 | -1.216 | 0.431 | 3.22285E-15 | Down |
| S100A7 | -1.227 | 0.427 | 1.38603E-08 | Down |
| APOC2 | -1.373 | 0.386 | 3.35474E-20 | Down |
| SLAIN2 | -1.440 | 0.369 | 2.95387E-05 | Down |
| SUB1 | -1.666 | 0.315 | 1.09449E-21 | Down |
| PARP1 | -1.783 | 0.290 | 8.37074E-21 | Down |
| APOC3 | -2.178 | 0.221 | 7.59111E-30 | Down |
| KRTDAP | -2.484 | 0.179 | 5.17739E-22 | Down |
| LOXL3 | -3.135 | 0.114 | 3.06367E-10 | Down |
